# Evaluating the predictive performance of serological assays in identifying orthoflavivirus infection and serostatus

**DOI:** 10.64898/2026.12.18.26370875

**Authors:** Marco Hamins-Puertolas, Anchita Puri, Michelle Premazzi Papa, M. Catherine Muenker, Marie-Fabrice Gasasira, Jaqueline S. Cruz, Nivison Nery, Esther Adekomi, Adriana Gallagher, Bachir Assao Neino, Lauren Bahr, Joseph Lu, Juan P. Aguilar Ticona, Federico Costa, Guilherme S. Ribeiro, Daiana de Oliveira, Ruchira Khosavanna, Darunee Buddhari, Taweewun Hunsawong, Aaron Farmer, Kathryn A. McGuckin, John S. Brooks, Maclaine A. Parish, Sabra L. Klein, Sopon Iamsirithaworn, Matthew H. Collins, Jessica Vanhomwegen, Shirin Kalimuddin, Eng Eong Ooi, Ricardo Khouri, Sindiso Nyathi, Stephen J. Thomas, Mitermayer G. Reis, Michael White, Albert I Ko, Kathryn Anderson, Henrik Salje, Adam Waickman, Derek A.T. Cummings

**Author notes:** Equal contribution (Albert I Ko, Kathryn Anderson, Henrik Salje, Adam Waickman, Derek A.T. Cummings).

## Abstract

Multiplexed serological assays are an important next step in characterizing the dynamics of co-circulating, antigenically related pathogens such as orthoflaviviruses. Here we compare the performance of two multiplexed assays, based on the Meso Scale Discovery (MSD) and Luminex platforms, in their ability to quantify binding antibody responses, predict the occurrence of infection, and serostatus of dengue virus (DENV) and Zika virus (ZIKV). We tested multiple longitudinal and hospital-based cohorts from Brazil, Thailand, and the United States with well-characterized DENV and ZIKV exposure histories. We found high correlation between the two assays (ρ = 0.89-0.93) when tested against DENV1-4 and ZIKV NS1 IgG along with high correlation between each assay and the field’s gold standard serological assay, plaque reduction neutralization test (PRNT), (MSD: ρ = 0.76, Luminex: ρ = 0.70). The assays perform consistently in inferring and differentiating DENV and ZIKV infections (MSD: AUC 0.92-0.96 and Luminex: AUC 0.92-0.96). However, the Luminex assay outperformed MSD in differentiating infecting DENV serotype (MSD: AUC 0.73 and Luminex: AUC 0.87), a difference driven by the inclusion of the envelope domain III (EDIII). We also tested the ability of both assays to differentiate serostatus for DENV, ZIKV, and both viruses, and found similar capabilities for differentiation (MSD: AUC 0.93, Luminex: AUC 0.92). Our comparison and characterization provide a foundation for the implementation of these multiplexed assays as rapid, cost-effective alternatives to traditional assays in resource-limited settings and for high-throughput deployment in surveillance programs.

## Introduction

Arboviruses are a major global concern, with hundreds of millions of infections estimated to occur each year^1,2^. Dengue virus (DENV) and Zika virus (ZIKV) are two of the most important arboviruses due to their high burden and the birth complications that can result from infections, respectively^1,3^. Their antigenic similarities lead to cross-reactive serological responses, often making differentiating these viruses from one another using serological assays difficult^4–9^. In addition, current serological methods like hemagglutination inhibition assay (HAI), plaque reduction neutralization test (PRNT), and enzyme-linked immunosorbent assay (ELISA) are low-throughput and provide single-antigen readouts, leaving considerable need for the development of improved and more cost-effective surveillance tools^7,10^.

The validation of multiplex platforms on well-characterized samples is an important step in their development. Two of the most used are the Mesoscale Discovery System (MSD), an immunoassay platform that detects an electrochemiluminescent signal of antibody binding, and Luminex, a bead-based immunoassay. These methods have been previously validated across various pathogens with high sensitivity and specificity^11–13^. In addition to multiplexing, a major benefit of these platforms is their large dynamic range, leading to lower limits of detection than alternative serological techniques^14^. The two platforms have inherent differences including available antigen slots (10 for MSD and 50 to 500 for Luminex assays, depending on the available reader) and dynamic ranges, which may contribute to their classification performance^15^. Previous work has demonstrated similar performance of these platforms in their ability to quantify cytokines and SARS-CoV-2 antibodies, but currently, no predictive comparison for the identification of DENV and ZIKV infections or serostatus exists for these platforms, with previous validation studies being highly platform or pathogen specific^15–19^. Importantly, no study has separated the contribution of each platform from the selected antigen content.

Here we develop an analytical framework to compare two multiplexed assays in detecting recent DENV and ZIKV infection across Brazil and Thailand and identify factors associated with their predictive performance. We identified six fundamental classification questions for the identification of DENV and ZIKV infections: (1) DENV infection vs. no infection, (2) ZIKV infection vs. no infection, (3) orthoflavivirus (DENV or ZIKV) vs. no infection, (4) DENV vs. ZIKV given infection, (5) DENV vs. ZIKV vs. no infection, and (6) DENV serotype, given the presence of DENV infection. We also tested their ability to distinguish serostatus (seronegative, DENV seropositive, ZIKV seropositive, and both DENV and ZIKV seropositive). We perform classification with multiple algorithms and performance metrics under an out-of-sample cross-validated methodology, enabling a robust head-to-head comparison of these platforms and their analyzed antigen sets.

## Methods

### Study populations and specimens

We analyzed a subset of specimens from previously described cohorts in Brazil, Thailand, and the United States with confirmed ZIKV and DENV infections^20–33^. The parent studies included longitudinal community cohorts, patient cohorts, and a DENV controlled human infection challenge cohort. For the present analysis, a subset of specimens was evaluated using both the MSD and Luminex platforms, allowing for the direct comparison of predictive capacity for each assay and antigen set. The resulting dataset consisted of 645 total samples from 220 individuals (range of 1-10 samples per individual). The contribution of samples from each dataset, relative timing of samples, and the type of confirmation of infection history found within this dataset are listed in Table 1 with demographic characteristics of all patients and community cohorts being reported in Table S1. Cohort descriptions, surveillance and confirmation methods and included specimens are provided in the Supplementary Methods.

**Table 1.** Analyzed datasets along with the number of subjects, samples, sample frequency (with noted days post symptom onset [DPSO] for acute illness investigations), and the reference group they are used as for infection classification.

| **Dataset** | **Subjects** | **Samples** | **Sampling frequency** | **Serostatus Definition** | **Infection Status Definition** | **Reference assay (n)** |
|---|---|---|---|---|---|---|
| Brazil cohort | 124 | 333 | -Semi-annual | ZIKV: PRNT<br>DENV: PRNT | ZIKV positive<br>(IgG3 inferred inf.) | HAI: 0<br>PRNT: 132 |
| Brazil hosp. | 26 | 49 | -0 DPSO<br>-5-20 DPSO<br>-2000+ DPSO | ZIKV: NA<br>DENV: NA | ZIKV positive<br>(PCR or serologically conf.) | HAI: 0<br>PRNT: 0 |
| US Travelers | 8 | 40 | -Acute + conv or just conv<br>-Semi-annual to annual follow up | ZIKV: NA<br>DENV: NA | ZIKV positive<br>(PCR or serologically conf.) | HAI: 0<br>PRNT: 0 |
| DHIM | 12 | 35 | -0, 28, 90 | ZIKV: IgG ELISA<br>DENV: IgG ELISA | DENV+<br>(virologically and serologically conf.) | HAI: 0<br>PRNT: 0 |
| KFCS cohort | 50 | 188 | -Annual<br>-0, 14, 28 DPSO | ZIKV: NA<br>DENV: HAI | DENV+<br>(PCR or serologically conf.) | HAI: 187<br>PRNT: 0 |

### Ethics statement

The protocols were approved by the Institutional Review Boards of the Oswaldo Cruz Foundation (Salvador, Brazil), the Thai Ministry of Public Health, the Walter Reed Army Institute of Research, Yale University, Emory University, the State University of New York Upstate Medical University (SUNY-UMU), and the Department of Defense’s Human Research Protection Office. Written informed consent was obtained from participants or their guardians, with assent obtained from children as applicable.

### Assays

Serum or plasma samples were run in singlet using multiple serological assays: a multiplex electrochemiluminescence assay (Meso Scale Discovery, Rockville, MD), a multiplex bead-based immunoassay (Luminex), and conventional reference assays: Hemagglutination inhibition assay (HAI) and Plaque Reduction Neutralization Test (PRNT).

The custom MSD panel (a U-Plex Development Pack, 7-assay, Catalog #K15232N-4) comprised recombinant NS1 proteins from six orthoflaviviruses: ZIKV, DENV1–4, and Japanese encephalitis virus (JEV). Plasma was diluted 1:1000 and read as electrochemiluminescent values. The Luminex assay consisted of 49 analytes, of which we analyze 26 here that were antigens from commonly circulating arboviruses (Table S2). This included nonstructural protein 1 (NS1) and virus-like particles (VLP) sourced from commercial suppliers alongside recombinant orthoflavivirus envelope domain III (EDIII) and alphavirus envelope (E2) ectodomains produced at Institut Pasteur. The remaining 23 analytes were two control beads along with 21 antigens from other viral, bacterial, and parasitic pathogens. Serum was diluted 1:400 for IgG and responses expressed as the median fluorescence intensity (MFI). Antigen sources and strains, coupling procedures, and full immunoassay protocols for both platforms are provided in the Supplementary Methods and follow previously described methodology.^12,13^

HAI was conducted in the (Kamphaeng Phet, Thailand) KFCS cohort while in-house PRNTs were run independently in both the KFCS and Brazil cohorts following previously described protocols^34,35^. Samples with a non-inhibitory HAI or PRNT assay titer of 1:10 were annotated as <10. Virus strains are listed in the Supplementary Methods.

### Infection and serostatus definitions

Longitudinal samples were used to create intervals where the starting and ending sample titers were used for model training and testing. True positive infections were defined using virological and serological outcomes depending on the dataset (Table 1): In brief, infections were defined using PCR or seroconversions with a ≥4-fold rise in either of the available reference titers. True negatives (i.e., individuals without an infection between the sequential blood draws) were any interval where the geometric mean ratio between the start and end samples across all four serotypes of DENV and ZIKV was one or smaller for the available reference assay (PRNT or HAI). We relaxed this assumption in sensitivity analyses.

Serostatus was defined using the PRNT and HAI cut-offs from samples where available (Brazil and Thai cohorts). An individual was classified as seronegative if they had no antibody responses at a 1:10 dilution on either PRNT and HAI assays across all four DENV serotypes and ZIKV. In Thailand, where ZIKV HAIs were not available, individuals were assumed to be seronaive if they were seronegative to all measured orthoflaviviruses (DENV1-4 and JEV). All dengue human infection model (DHIM) samples were pre-screened using Euroimmun DENV, West Nile virus (WNV), and ZIKV IgG ELISA to ensure they were orthoflavivirus naïve at baseline (Lübeck).

### Descriptive statistics

Spearman correlation coefficients were calculated to describe the relationship between antibody titers across platforms and antigens, and the geometric mean (gm) was used to visualize an individual’s serological response to all four DENV serotypes simultaneously.

### Classification framework and metrics

We analyzed the performance of each assay to predict infection status across the six different classification questions (Q1-Q6) outlined above (Figure S1). The first four (1-4) were binary while the last two (5-6) were multiclass classification questions. For Q1-4 we ran random forest, elastic-net regularized logistic regression, and support vector machine while for Q5 and Q6 we ran random forest, naive Bayes, and multinomial logistic regression (R packages randomForest v4.7.1.1, glmnet v4.1.8, e1071 v1.7.16). Performance was assessed by area under the receiver operating characteristic (AUC), area under the precision recall curve (AUPRC), and Brier scores, defined in the Supplementary Methods, reporting the mean and range for each model and performance metric combination across both assays.

To ensure direct comparisons of the two assays (i.e. MSD and Luminex) across comparable datasets, both groups were fit on the same fold assignments and predictions performed on the same held-out subset. We performed this with a subject-grouped 5-fold cross-validation-based approach, repeated ten times, so that all intervals from one subject remain together in the same fold. We then aggregated all predictions across the cross validated repeats to compute the accuracy scores for each group on its out-of-fold predictions. For each metric we took the difference between the predictive scores for each group to estimate the ΔAUC, ΔAUPRC, and ΔBrier scores. Note that all ΔBrier scores were sign-flipped to ensure consistent interpretation across the three Δ scores (i.e. performance increased with increasing Δ scores). We then resampled all subjects with replacement 2000 times and reran the above to build a distribution of Δ scores from which we report mean and 95% quantiles. Significance was defined as any 95% CIs that did not contain zero.

For serostatus classification, we applied the same framework to distinguish between four main serostatus possibilities (seronegative vs. DENV vs. ZIKV vs. DENV+ZIKV). The choice of gold standard serostatus samples was performed by identifying the samples we were most confident in both DENV and ZIKV serostatus including DHIM samples, confirmed to be orthoflavivirus naïve prior to DENV inoculation, and Brazil cohort samples with PRNT data available prior to the ZIKV epidemic. The number of datapoints that contributed to each question from the five datasets is visualized in Figure S1.

### Sensitivity analyses

To further identify what drives differences in question-specific performance across the two assays we reran the classification framework above while varying the antigens included, how negative controls were defined, and stratified predictive performance by baseline serostatus at the start of an interval to test whether pre-existing orthoflavivirus immunity impacts classification performance.

### Antigen importance and top-k feature selection

To identify which antigens drive predictive performance for each classification question, we ranked the antigens using random forest Gini importance within our subject-grouped 5-fold 10-repeat cross-validated methodology, recomputing this ranking independently within each training fold to remove biases in feature selection. We then aggregated these as a mean Gini-importance rank by platform and classification question (Table S6). We used this same process to determine how the number of antigens selected impacts predictive performance for each question and platform, selecting each fold’s top k antigens and evaluating performance on the held-out fold (Supplementary Methods).

## Results

### Descriptive analyses

We assessed the correlation between MSD and Luminex antibody responses across all available longitudinal samples to quantify whether any divergent signal persists in these assays. We found high correlation between MSD and Luminex NS1 IgG across all four DENV serotypes and ZIKV (Spearman’s ρ = 0.89-0.93, Figure 1). These correlations varied by dataset and pathogen, with underlying immunity and infection history likely modifying these relationships (Figure S2, Table S3). The Brazil Zika patient cohort consistently registered the highest correlation across all five pathogens, while samples from DHIM had the lowest average correlation (ρ=0.81), driven primarily by the substantially weaker correlation observed for ZIKV (ρ=0.21). The MSD assay appeared to have a wider dynamic range, with Luminex titers hitting asymptotic values for some outcomes, most visibly in DENV-2 and DENV-3. There was high correlation between both MSD and Luminex NS1 IgG with the other DENV and ZIKV domains (VLP and EDIII) tested on the Luminex platform (ρ=0.76 and 0.72 respectively, Table S4). Both platforms present similar pictures of the post-infection trajectory for both ZIKV and DENV confirmed infections (Figure S3).

**Figure 1.**
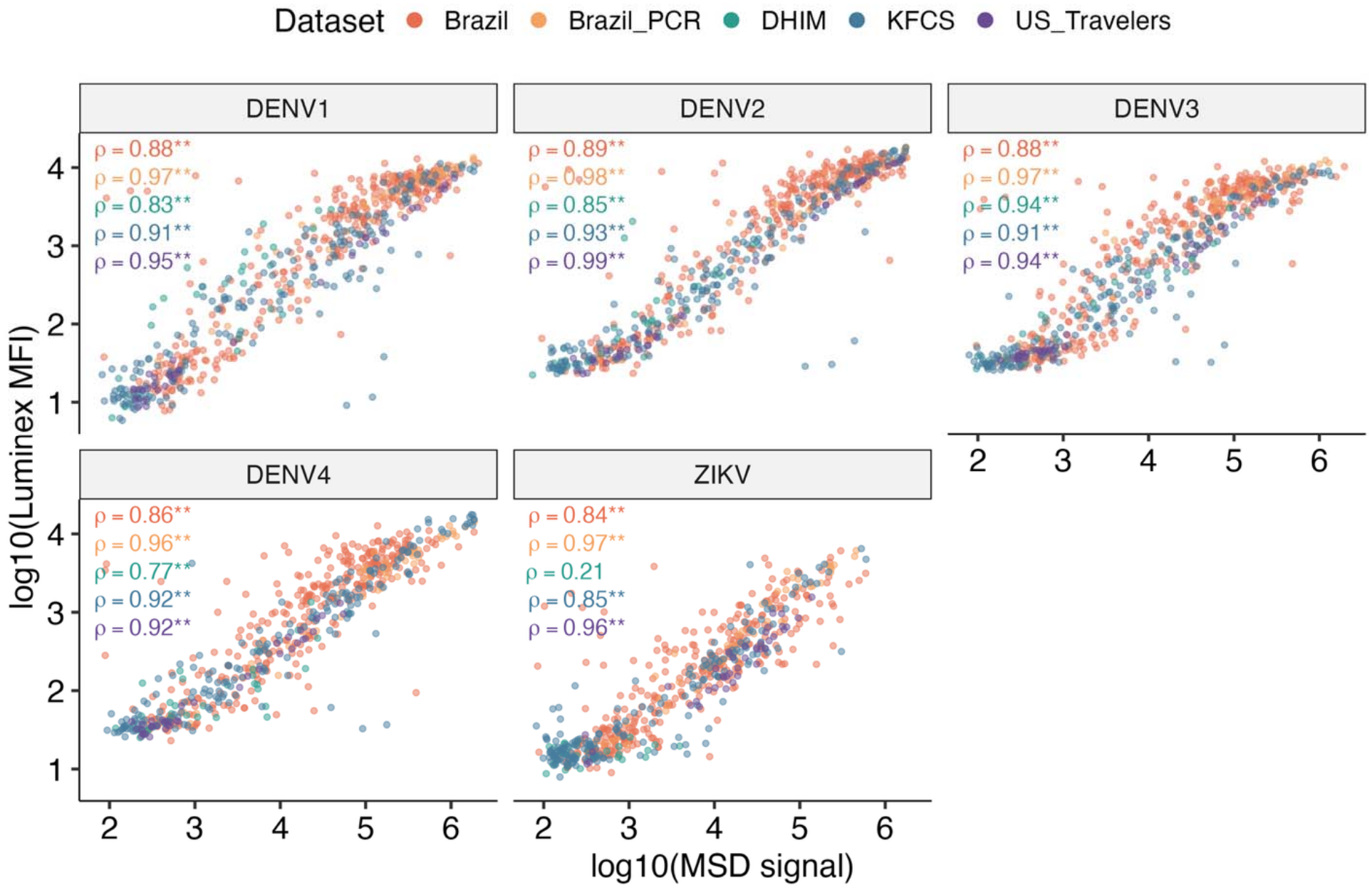
Correlation structure between MSD and Luminex NS1 IgG for DENV1-4 and ZIKV colored by the dataset of interest. Spearman correlation coefficients (ρ) are reported for each dataset and antigen combination. Correlation coefficient significance is noted with * for p<0.05 and ** for p<0.001. Alt text: Grid of five scatter plots comparing MSD and Luminex NS1 IgG signal for DENV1–4 and ZIKV. In every panel, points from all five cohorts fall along a tight positive diagonal, indicating strong agreement between platforms.

When compared to PRNT titers, both MSD and Luminex NS1 IgG had similar patterns (ρ=0.49-0.83 across platform and assay combinations), although variation across sites led to cohort specific differences, with the KFCS cohort’s PRNT correlation consistently lower than Brazil’s in all but DENV-4 (Figure S4).

### Classification

We found that in head-to-head predictive performance metrics, the MSD and Luminex assays performed comparably across Q1-Q5, with overlapping performance ranges across the two assays (Table 2 and Figure 2). For these first five questions, focused on the identification of DENV, ZIKV, and non-infection events, both platforms had high performance, with AUCs ranging from 0.92 to 0.96. For Q6, related to the prediction of infecting DENV serotype, the Luminex platform outperformed the MSD platform with AUCs consistently higher (0.87 and 0.73 respectively). Using the cross-validated performance metric comparison methodology we found that for Q1 and Q3-Q5 the platforms had similar predictive performance (Figure 2). For Q2 (inferring ZIKV infections), MSD does perform significantly better under two of nine classification model and performance metric combinations (Figure 2). This same approach showed that the Luminex platform outperformed MSD for Q6 (inferring infecting serotype), in six of nine classification model and performance metric combinations. Overall, evidence points to similar predictive performance between MSD and Luminex in the classification of infections while Luminex performs significantly better at differentiating infecting DENV serotypes.

**Figure 2.**
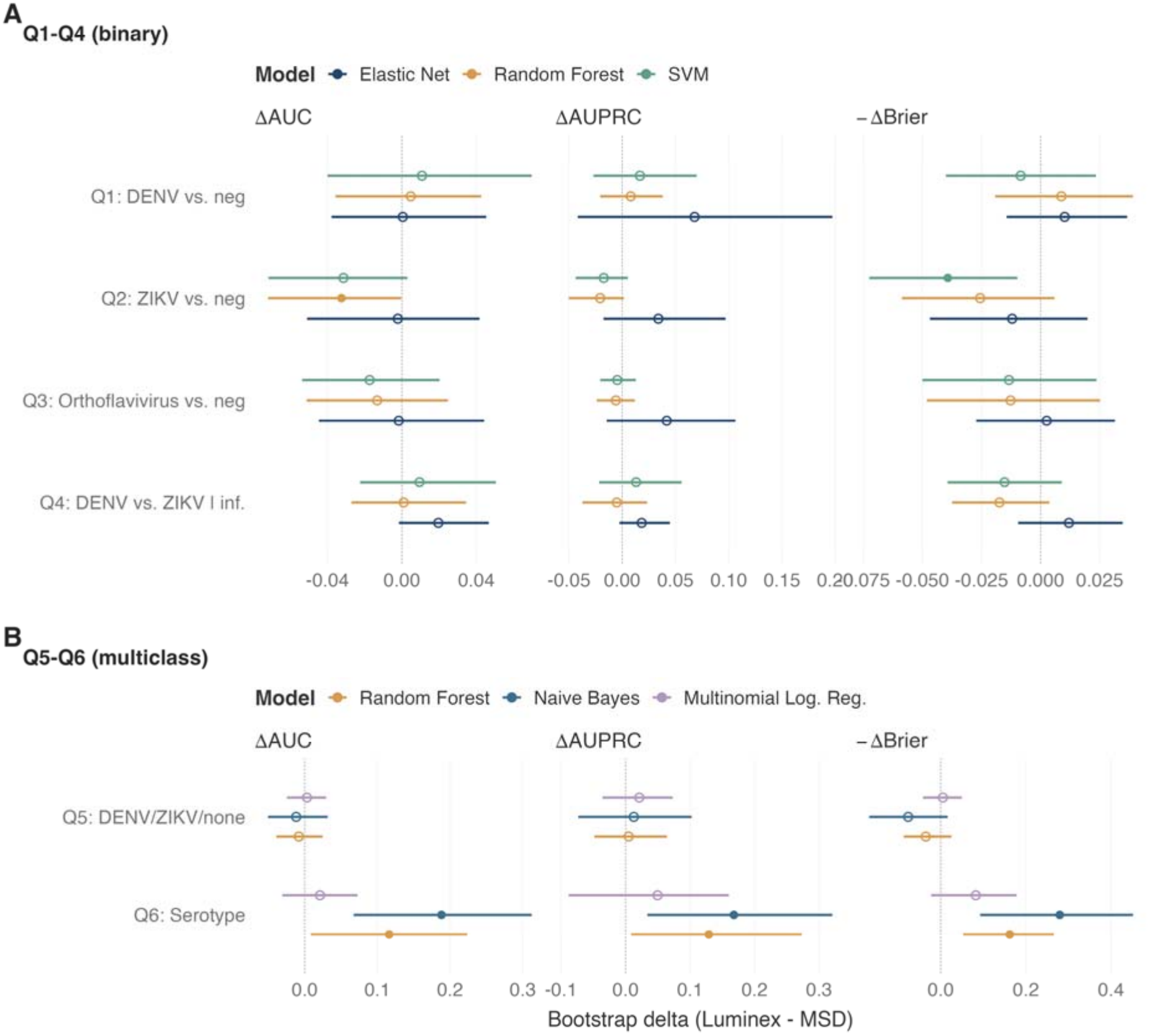
Bootstrapped cross-validated differences in AUC, AUPRC, and negative Brier scores between the Luminex and MSD platforms for all inference questions (Q1-Q6), with the mean (point) and 95% confidence intervals (lines) of each modeling approach being presented, with significance indicated by a filled in point. Positive delta demonstrates increased predictive capabilities of the Luminex platform while negative delta scores demonstrate increased predictive capabilities of the MSD platform. Alt text: Forest plot of bootstrapped Luminex-minus-MSD differences in AUC, AUPRC, and negative Brier score across six classification questions. Most intervals cross zero. The serotype question (Q6) shows a clear positive shift favoring Luminex.

**Table 2.** Performance of each assay across the six classification questions. Complete results across all performance metrics found in Table S5.

| **Question** | **MSD AUC** | **Luminex AUC** |
|---|---|---|
| Q1: DENV inf vs none | 0.92 (0.91-0.93) | 0.93 (0.92-0.93) |
| Q2: ZIKV inf vs none | 0.96 (0.93-0.98) | 0.94 (0.94-0.94) |
| Q3: Orthoflavivirus vs none | 0.94 (0.93-0.95) | 0.93 (0.93-0.93) |
| Q4: DENV vs ZIKV given inf | 0.96 (0.96-0.96) | 0.96 (0.96-0.98) |
| Q5: DENV vs ZIKV vs none | 0.92 (0.91-0.93) | 0.92 (0.91-0.93) |
| Q6: DENV serotype given DENV inf | 0.73 (0.61-0.90) | 0.87 (0.84-0.93) |

### Antigen-specific differences

To determine what is leading to the performance differences between the Luminex and MSD panels we performed an antigen-decomposition approach where for the three major antigen subgroups (NS1, VLP, and EDIII) measured on Luminex we compared the predictive performance of all potential antigen group combinations (Figures S5A-E). For infection classification questions (Q1-Q5), NS1 alone performs better than VLP and EDIII or as well as any combination of the antigen subgroups, suggesting that the addition of VLP and/or EDIII provided no significant increase in predictive performance for these tasks. This Luminex NS1 subgroup (and most other combinations of two or more subgroups) performed similarly to the entire MSD panel. For Q6 we found that EDIII consistently outperforms MSD in addition to the NS1 (ΔAUC 0.23, 95% CI 0.10-0.37; ΔAUPRC 0.37, 95%CI 0.19–0.50; ΔBrier −0.30, 95%CI −0.47-−0.14) and VLP (ΔAUC 0.22, 95% CI 0.11-0.33; ΔAUPRC 0.38, 95% CI 0.17-0.50; ΔBrier −0.19, 95% CI −0.31-−0.08) subgroups across all three performance metrics (Figure 4, aggregated in Figure S5F). EDIII being the primary driver of Luminex’s serotyping advantage over MSD was further substantiated by the fact that the addition of EDIII to NS1+VLP led to significant improvement (ΔAUC 0.14, 95% CI 0.07-0.21).

The contribution of each antigen to the classification questions using the Gini importance is reported in Table S6. On both platforms, ZIKV NS1 was among the most important antigens for Q2, Q4, and Q5, becoming less relevant for the questions where ZIKV infection is not being directly inferred (Q1, Q3, and Q6). On Luminex, both ZIKV VLP and EDIII also present as major antigens for most of Q2-Q5. For Q2 and Q6 Usutu virus (USUV) NS1 was identified as one of the top five most important antigens yet is not known to circulate in Brazil or Thailand and likely represents a cross-reactivity pattern. The inclusion of USUV and other arbovirus antigens (WNV and YFV) did not lead to significant increases in predictive performance across the six classification questions (Figure S6). In Q6, no antigens consistently ranked in the top three most important antigens, further demonstrating the need for a larger antigen space for this classification question.

We subsequently analyzed how the addition of each successive antigen, incorporated by their ranked Gini importance within each cross-validation set, impacts predictive performance (Figures 3, S7A-B). For Q1-Q5, we found similar patterns of diminishing returns across both platforms with the MSD platform performance plateauing at around three to five antigens while this occurs on the Luminex platform at around ten antigens (except for Q1 where performance peaked at five antigens). For Q6 a similar pattern emerges for Luminex at approximately ten antigens, while MSD performance rises steadily. Consistently, the maximal predictive performance of MSD is reached with fewer antigens, often outperforming Luminex with the same number of antigens (Figure 3, Q2-Q5).

**Figure 3.**
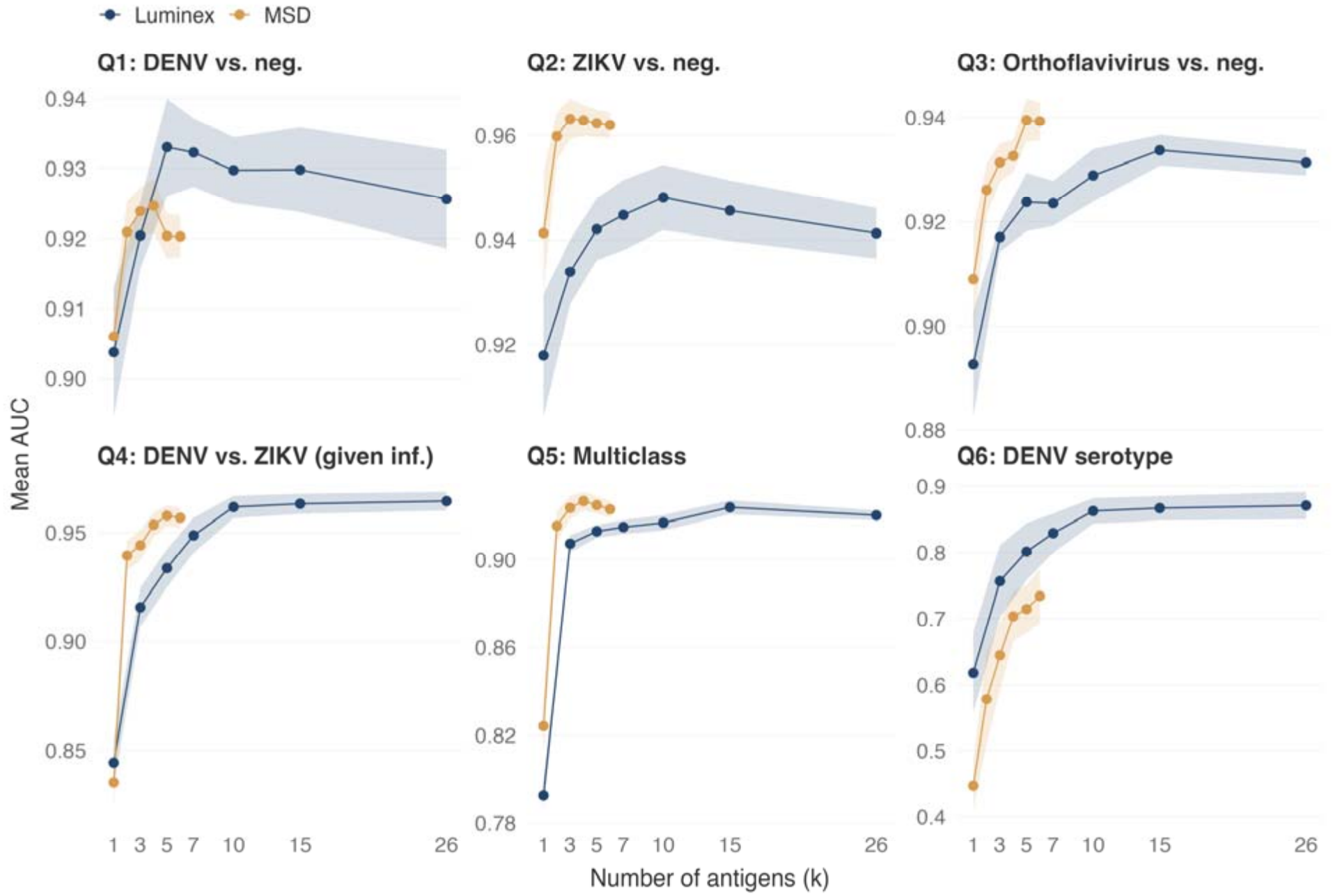
Nested cross validated AUC for all six inference questions (Q1-Q6) conducted on the top-k antigens selected from all 26 arboviral Luminex (blue) or MSD (orange) antigens with the mean (solid points and lines) and 95% confidence bands across all classification model approaches. Alternative performance metrics reported in Figures S7A-B. Alt text: Six line charts show how the mean AUC changes as a function of antigens included, comparing Luminex and MSD. Both platforms rise steeply then plateau. MSD plateaus after three to five antigens while Luminex plateaus by about ten included antigens. In only the serotype classification question (Q6) does Luminex end higher.

**Figure 4.**
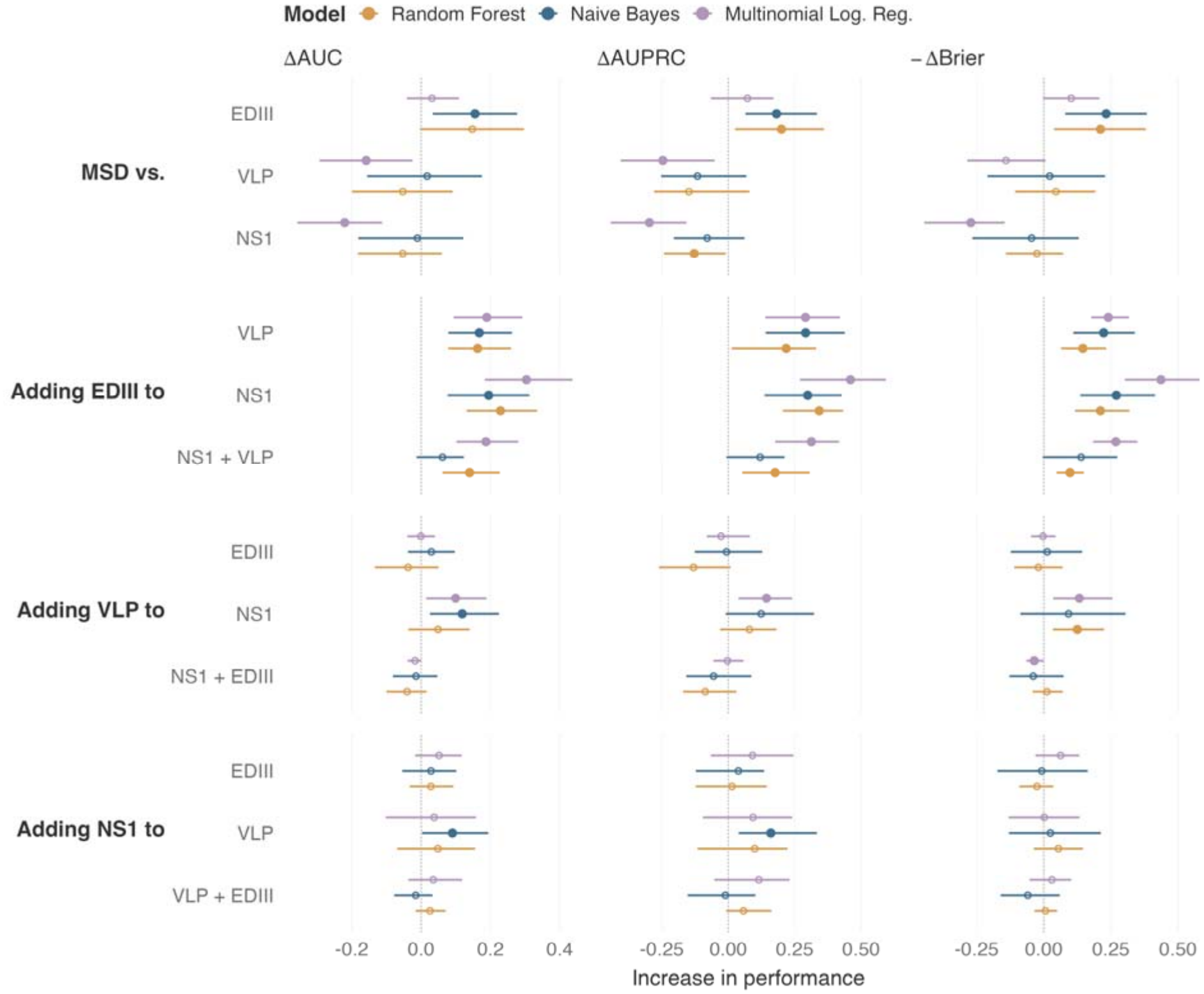
Marginal impact of antigen addition for Q6 (DENV serotype classification). Bootstrapped cross-validated differences in AUC, AUPRC, and negative Brier scores are presented for all three predictive modeling approaches (random forest, naive Bayes, and multinomial logistic regression). Means (point) and 95% confidence intervals (lines) are presented, with significance indicated by a filled in point. Positive delta demonstrates increased predictive capabilities for the second set of antigens. Alt text: Forest plot of antigen-set comparisons for DENV serotype classification (Q6). Comparisons involve incorporating different antigen sets (EDIII, VLP, and NS1) to the non-overlapping antigen sets (on Luminex). The addition of EDIII consistently led to increases in performance. Adding VLP or NS1 to sets that already contain EDIII produces no shift. Direct comparison of MSD to the EDIII antigen set from Luminex led to a significant increase in performance while independent comparisons with VLP, and NS1 antigen sets from Luminex produce no significant improvements in performance.

### Sensitivity analyses

We performed two main sensitivity analyses, quantifying how pre-interval serostatus and how the definition of the no-infection class impacts predictive performance. For the former, we split serostatus into seronaïve and seropositive (Figure S8A-C). We found that in general pre-existing orthoflavivirus immunity made discrimination between infection status more difficult for both platforms, with significant increases in performance when classifying seronaive subjects in some questions (Q1 and Q3). For Q4, the MSD platform classified seropositive subjects significantly worse than seronaïve ones (ΔAUC −0.064, ΔAUPRC −0.061, both CIs exclude 0). For Q5, both platforms performed significantly worse for seropositive subjects than seronaïve subjects (Luminex: ΔAUC −0.065, ΔAUPRC −0.092; MSD: ΔAUC −0.072, ΔAUPRC −0.150). For Q6, Luminex classification did not vary significantly by serostatus for AUC or AUPRC but was significantly worse for seropositive subjects using Brier score (ΔBrier 0.39, 95% CI 0.02-0.53). Although the sample size is small across these groups, this is consistent with the understanding that cross-reactivity can lead to lower serotype specificity in post-primary infections. Varying the definition of negative controls led to stable performance across most of the threshold range with the results being least stable at very low no-infection definitions due to low sample sizes and stabilizing around a threshold of one (Figure S9).

### Serostatus inference

We measured the ability of both platforms to infer ZIKV and DENV serostatus. The distribution of these serostatus definitions across the NS1 antigens in both panels can be found in Figures S10 and S11. We found that both panels performed similarly well in their ability to differentiate the four different serostatus groups (seronegative, ZIKV seropositive only, DENV seropositive only, and both ZIKV and DENV seropositive) with all predictive metrics being consistent across both full panels (Table S7, MSD AUC: 0.93, Full Luminex panel AUC: 0.92). When just the eight available NS1 antigens from Luminex were run we found similar performance across the performance metrics, suggesting the inclusion of VLP and EDIII did not lead to increased serostatus prediction (Table S7).

## Discussion

For longitudinal cohorts, leveraging serological data has proven to be a useful tool in identifying the epidemiological and immunological patterns of many pathogens, and the choice of serological assay platform is a vital step in this process. Although non-scientific factors like cost, throughput, and machine access often play a major part in the final selection of a serological assay, inherent differences in the performance of assays could lead to substantive differences in inference and in turn public health decisions. Here we compare two orthoflavivirus multiplexed assays built on two of the major multiplex serological platforms (MSD and Luminex), directly comparing the NS1 antigen across these platforms and quantifying how the inclusion of additional antigens impacts performance on Luminex.

We found that depending on the question of interest, the two platforms can perform similarly well, a similar conclusion to previous work that has compared the two, albeit for different applications^15–19,36^. For both infection detection and serostatus classification, the platforms perform interchangeably, suggesting non-scientific factors could drive selection for these objectives. Given the same number of top performing antigens we found that MSD can outperform Luminex for some classification questions, potentially due to the wider dynamic range of MSD as well as antigen differences across the platform (e.g. strain differences).

However, the performance of Luminex reaches similar peaks due to its inclusion of many antigens that, although highly correlated, and thus independently each providing less additional information than the equivalent MSD antigens, in aggregate provide similar classification performance^37^. For some questions (specifically the identification of DENV serotype), we find that antigen content is what drives the performance edge of Luminex over MSD. The inclusion of the serotype specific EDIII antigen set leads to increased predictive power, likely due to it carrying type-specific neutralizing epitopes^5,38–40^. Antigen importance is consistent (NS1 and EDIII antigens consistently rank highly in classification importance) suggesting a reduced antigen set could be developed without sacrificing predictive capabilities, although some care would have to be taken as the antigen importance ranks do vary by the classification problem of interest.

This work has some limitations. In particular, the contribution of each cohort to the total sample size and to each infection group (DENV confirmed, ZIKV confirmed, and non-infection events) and each serostatus group was asymmetric, potentially leading to unmeasurable biases. These biases are not identifiable due to the infection group and cohorts from which they come being completely correlated (i.e. there are no ZIKV confirmed infections in KFCS). This also means we are unable to truly test the generalizability of these models across diverse orthoflavivirus exposure histories found in regions of the globe not represented here. In addition, some of the outcome labels were defined serologically (e.g. ZIKV and DENV infections and serostatus are predominantly ELISA IgG3 and HAI/PRNT inferred respectively) along with no cell mediated immune responses being considered, both of which may inflate the predictive performance of the tested assays. Dengue titers are also dynamic, and the resulting predictive performance of infection inference is reflective of the relative timing of samples^41,42^. For infection inference, we primarily analyzed paired samples taken 6-12 months from one another, making the application of these results more relevant to longitudinal serological cohort analysis than clinical settings.

Future work should explore the additional benefits of including other isotypes (IgM and IgA) in inferring orthoflavivirus infections and infecting serotype, which could provide further evidence of the utility of parallel isotype analyses that some platforms contain. In addition, our findings are tied to the specific antigens and their preparation used in these two multiplexed assays.

Together these analyses demonstrate that the two platforms perform interchangeably for most classification questions, and that when they do not, relevant antigen content, not platform, is what determines the predictive performance. Analyses of this type can provide actionable results for panel-design guidance for orthoflavivirus serosurveillance and more generally for multiplex serological panel design.

## Disclaimer

The views, opinions and/or findings contained in this manuscript are those of the author and do not necessarily reflect the views of the Department of War and should not be construed as an official DoW/Army position, policy or decision unless so designated by other documentation. No official endorsement should be made. Reference herein to any specific commercial products, process, or service by trade name, trademark, manufacturer, or otherwise, does not necessarily constitute or imply its endorsement, recommendation, or favoring by the U.S. Government. The investigators have adhered to the policies for protection of human subjects as prescribed in DoDI 3216.02.

## Data Availability

Deidentified data and code is available at github.com/marcohamins/Luminex_MSD_comparison.

## Code and data availability

Deidentified data and code is available at github.com/marcohamins/Luminex_MSD_comparison.

