## Supplementary Materials for "Evaluating the predictive performance of serological assays in identifying orthoflavivirus infection and serostatus"

**Supplementary Methods**
*S1. Study populations and specimens*
Brazil (Pau da Lima cohort) The Pau Da Lima prospective community cohort was established in Salvador, Brazil, in 2002 for longitudinal surveillance of leptospirosis and arboviruses and has been followed up to the present, while we analyzed a subset of samples collected between 2014 to 2024. ZIKV circulated extensively in this population during the 2015 epidemic, with approximately 70% of residents estimated to have been exposed.^21^ Individual DENV and ZIKV serostatus was defined using PRNT data while paired IgG3 ELISA and PRNT serological data were used to infer infection events. The diversity of arboviral exposure histories and the high yellow fever virus (YFV) vaccine coverage provide an interesting and well-defined setting in which to test the predictive performance of the two platforms.^22,23^ In this analysis, we included 124 participants with specimens spanning the pre-epidemic (2014), epidemic (2015-2016), and post-epidemic periods, with longitudinal sampling every six months extending into subsequent years.

Thailand (KFCS - Kamphaeng Phet cohort) Specimens from a prospective community-based dengue study based in Kamphaeng Phet, Thailand, since 2015 were analyzed. This setting had substantial ongoing and historical DENV transmission identified using baseline HAI serostatus definitions, inferred recent infections from paired serological (HAI) data, and an active acute-febrile illness surveillance program that used RT-PCR to identify active infections. This along with high Japanese encephalitis virus (JEV) vaccination coverage, provided another well-defined setting to assess predictive performance in a population exposed to multiple orthoflaviviruses.^24,25^ The included dataset contained longitudinal specimens from 50 participants for whom they or another household member experienced a PCR-confirmed DENV infection during the interval of interest. Longitudinal data from yearly sampling allowed for baseline pre-infection specimens to define serostatus.

Brazil Zika cases We included specimens from 26 individuals who presented with clinical manifestations consistent with ZIKV infection during the 2015-2016 ZIKV outbreak in Salvador, Brazil.^26^ Individuals had a PCR-confirmed ZIKV infection, with samples collected during the acute and convalescent phases of their illness, and a subset of individuals providing subsequent follow-up samples multiple years after initial symptom onset^27^. These data were previously used to evaluate the performance of MSD NS1 assays in confirmed ZIKV infections.^20^

US Zika cases We analyzed specimens from eight symptomatic individuals who were clinically evaluated at Emory University following travel-associated ZIKV exposure (either via recent travel history or reported sexual contact with a recent traveler with symptomatic illness) ^28,29^. ZIKV infection was established using PCR and/or serological testing. These participants were likely orthoflavivirus-naïve prior to infection and in turn provided serum specimens up to 883 days after infection.

Dengue human infection model (DHIM) Specimens from twelve orthoflavivirus-naive adult subjects who participated in a controlled human DENV infection model study in the U.S. were included. Participants were experimentally inoculated with characterized partially-attenuated strains of DENV-1 and DENV-3 and followed prospectively for clinical symptoms and immune responses^30–33^. Due to the lack of prior orthoflavivirus exposure, this model provided a controlled setting in which ZIKV-directed assay responses following DENV infection could be interpreted as cross-reactivity rather than pre-existing immunity. Specimens were collected immediately before inoculation and approximately 28 and 90 days post-inoculation.

*S2. Ethics statement*
The surveillance study for arboviral infections among participants with acute febrile illness was approved by the Institutional Review Board of the Oswaldo Cruz Foundation (Salvador, Brazil), and written informed consent was obtained from all participants.

The Kamphaeng Phet cohort protocol was approved by the Institutional Review Board of the Thai Ministry of Public Health, the Walter Reed Army Institute of Research, and collaborating institutions.

The Pau da Lima cohort protocol was approved by the Institutional Review Board of the Oswaldo Cruz Foundation, Salvador, Brazil, and Yale University.

The U.S. Traveler study was reviewed and approved by the institutional review board at Emory University.

The DHIM and associated analysis were approved by the State University of New York Upstate Medical University (SUNY-UMU) and the Department of Defense’s Human Research Protection Office.

Written informed consent was obtained from participants or their guardians, with assent obtained from children as applicable.

*S3. Assay Protocols*
Meso Scale Discovery (MSD) platform immunoassay
Custom immunoassays were created using a U-Plex Development Pack (7-assay) from Meso Scale Discovery (MSD, Catalog #K15232N-4). This assay allows for up to 7 unique biotinylated antigens to coat each well of a 96-well plate. The custom MSD NS1 panel included recombinant NS1 proteins from six orthoflaviviruses: ZIKV (Suriname), DENV1–4 (Nauru/Western Pacific/1974, Thailand/16681/84, Sri Lanka D3/H/IMTSSA-SRI/2000/1266, Dominica/814669/1981), and JEV (SA-14-14-2) (Native Antigen) which were biotinylated and then mixed at a 1:1:1:1:1:1 ratio before being conjugated to an MSD linker protein which allows the antigens to coat the plate. 96-well MSD plates were coated with antigen conjugated with linker at room temperature shaking at 700 rpm for 1 hour. Plates were washed with MSD Wash Buffer (1X) then blocked at room temperature shaking at 700 rpm for 30 minutes with MSD Blocking Buffer A. Plates were washed, then plasma samples that had been diluted in MSD Diluent 100 were added to the plate and incubated at room temperature shaking at 700 rpm for 1 hour. Plasma samples diluted 1:1000. Plates were washed then coated with anti-IgG secondary antibody and incubated at room temperature shaking at 700 rpm for 1 hour. Plates were washed one final time and then coated with MSD Gold Read Buffer B and results were read on an MSD instrument. Raw data reported as electrochemiluminescent values, with further analysis performed using R and RStudio.

Luminex platform immunoassay
The complete methodology for the antigen development, manual orientated coupling of in-house recombinant proteins, automated coupling procedure, and the immunoassay protocol were outlined previously^12,13^. In brief, we used a bead-based multiplex immunoassay consisting of 49 analytes, of which we analyze 26 here that were antigens from commonly circulating arboviruses (Table S2). This included nonstructural protein 1 (NS1) and virus-like particles (VLP) sourced from commercial suppliers alongside recombinant orthoflavivirus envelope domain III (EDIII) and alphavirus envelope (E2) ectodomains produced at Institut Pasteur (Table S2). The remaining 23 analytes were two control beads along with 21 antigens from other viral, bacterial, and parasitic pathogens. EDIII and E2 were expressed as chimeric proteins fused to a modified alkylguanine-DNA alkyltransferase (SNAP) domain and coupled to microspheres using an oriented, two-step procedure to ensure optimal antigen presentation, while recombinant proteins lacking the SNAP-tag were coupled using an automated procedure adapted from the manual protocol. For the immunoassay, antigen-coupled beads were incubated with diluted serum (1:400 for IgG) washed and detected with an R-phycoerythrin-conjugated secondary antibody before being read on the Intelliflex system, with responses expressed as a normalized median fluorescence intensity (nMFI).

Reference assays
HAI and PRNT were used as reference assays for comparison with MSD and Luminex. HAI was conducted in the KFCS cohort while in-house PRNTs were run independently in both the KFCS and Brazil cohorts, and the specifics have been outlined previously^34,35^. In brief, DENV1-4 (BR-PE/97-42735, BR-PE/95-3808, BR-PE/95-3808, BR-PE/12-008) and ZIKV (BR-PE243/2015) were tested in Brazil while DENV1-4 (Thailand/16007/1964, Thailand/16681/1984, Philippines/16562/1964, Thailand/C0036/2006) and JEV (SA-14-14 vaccine strain) were tested in Thailand. Samples with a non-inhibitory HAI assay titer of 1:10 were annotated as <10. PRNT was performed on a subset of samples, with seropositivity defined by serum reducing the number of viral plaques by at least 50% (PRNT_50_) at a dilution of 1:10 or higher with a similar designation of <10.

*S4. Performance metrics*
To assess performance, we used area under the receiver operating characteristic (AUROC or AUC as reported here), area under the precision recall curve (AUPRC), and Brier scores. The first two metrics use different cut-off based curves (sensitivity and recall for AUC and precision and recall for AUPRC) that show how well a particular method can discriminate the outcome variable of interest. Brier score calculates how closely a predicted probability is to the ground truth with lower scores demonstrating better performance. Spearman correlation coefficients we use * and ** to signal significance at p<0.05 and p<0.001 respectively. The geometric mean (gm) was used to visualize an individual’s serological response to all four DENV serotypes simultaneously.

*S5. Top k-antigen selection*
For each platform (MSD: up to six antigens, Luminex: up to 26 of the arboviral antigens) and each value of k (from one up to the platforms max panel size), we refit the random forest importance rankings within each training fold and selected that fold’s top k antigens. We then evaluated classification performance on the held-out fold. Performance at each set of k antigens was averaged across the 10 cross-validated repeats, with 95% confidence intervals derived from the standard error of the repeats.

**Supplementary Figures**

**Figure S1.** Flow diagram of the five datasets and how their samples are used for the six infection classification and additional serostatus analyses. The number of intervals with no infection event, a ZIKV, and a DENV infection event are outlined within each dataset. Similarly, the number of samples for each serostatus possibility (seronegative, DENV seropositive, ZIKV seropositive, and both DENV and ZIKV seropositive) are presented. The total sample counts for each of the six classification questions and serostatus analysis are subsequently presented.

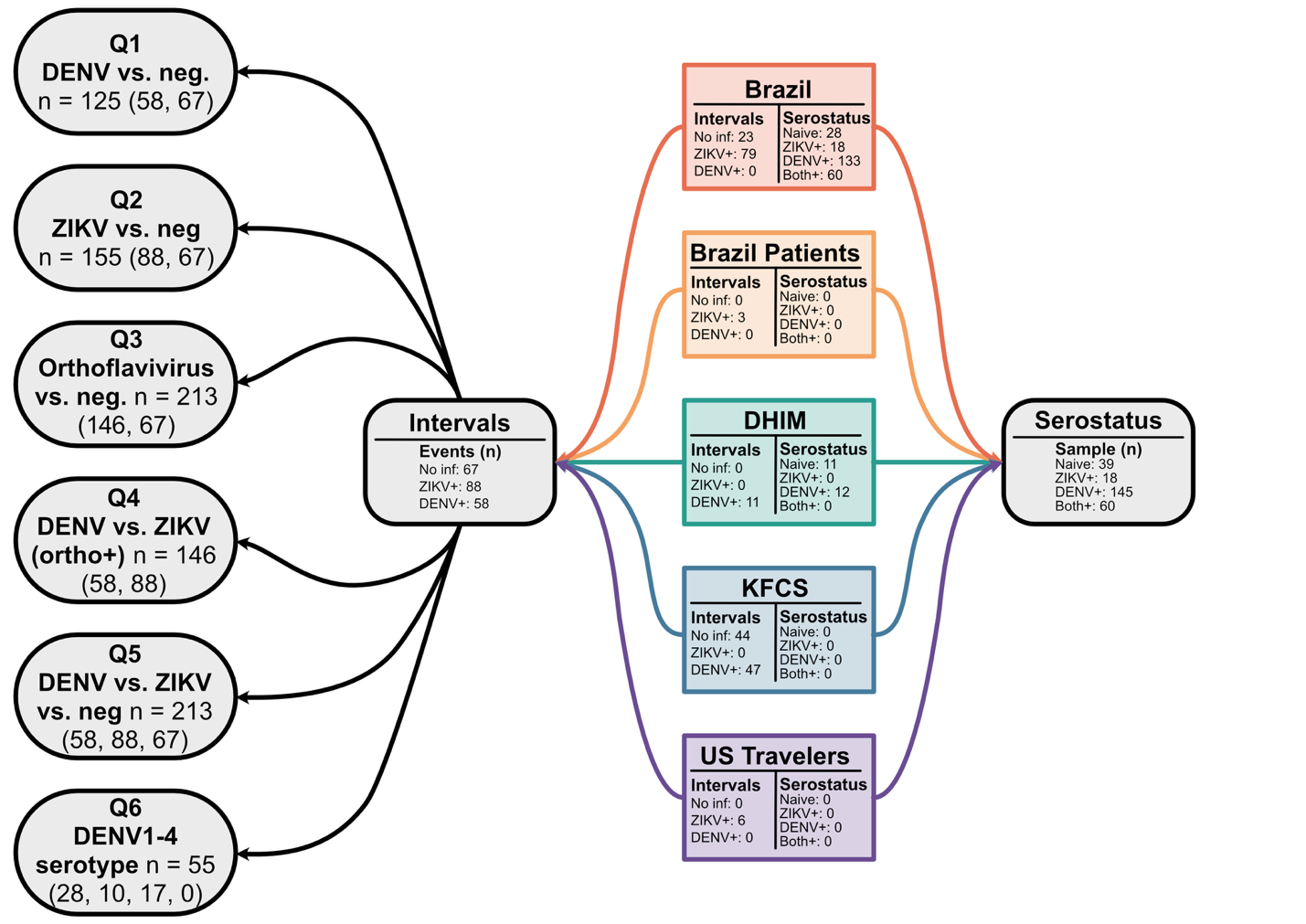

**Figure S2.** PCA reduction of (A) MSD and (B) Luminex assays colored by cohort, pre-interval serostatus, confirmed DENV, ZIKV, and no infection, and inferred infections. Centroids for each group are presented as a dark and larger color / shape combination.

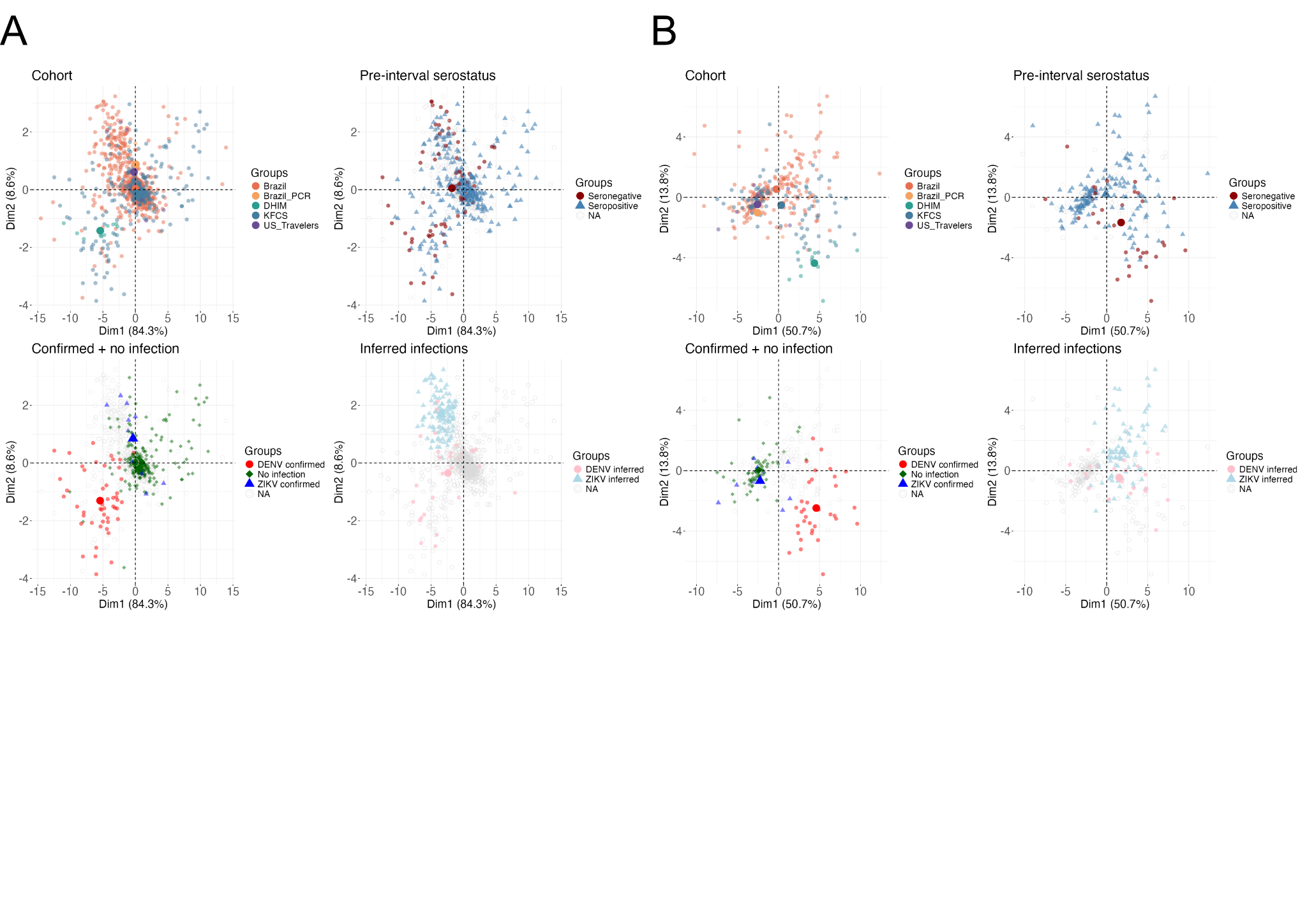

**Figure S3.** Antigen trajectories as a function of time since symptom onset for (A) MSD and (B) Luminex assays. Antigen trajectories for DENV1-4, and ZIKV are presented for four of the datasets (Brazil, DHIM, KFCS, and US Travelers) where we have available acute and convalescent samples around a confirmed orthoflavivirus infection. Brazil and US Travelers contain ZIKV infections while DHIM and KFCS contain confirmed DENV infections.

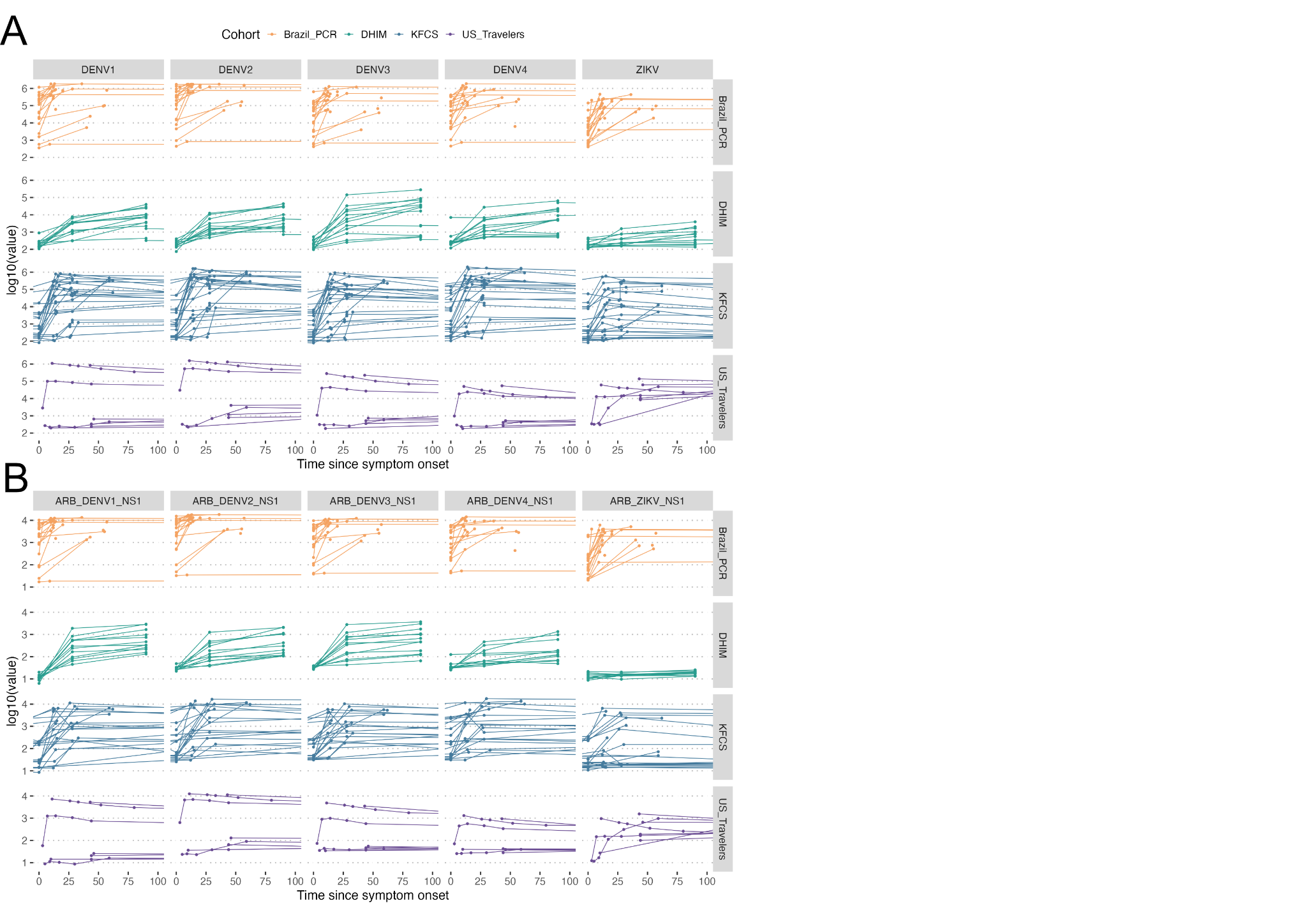

**Figure S4.** Correlation structure between PRNT and (A) MSD and (B) Luminex NS1 antigens for DENV1-4 and ZIKV. Spearman’s correlation is presented for the two cohorts where we have data (Brazil and KFCS).

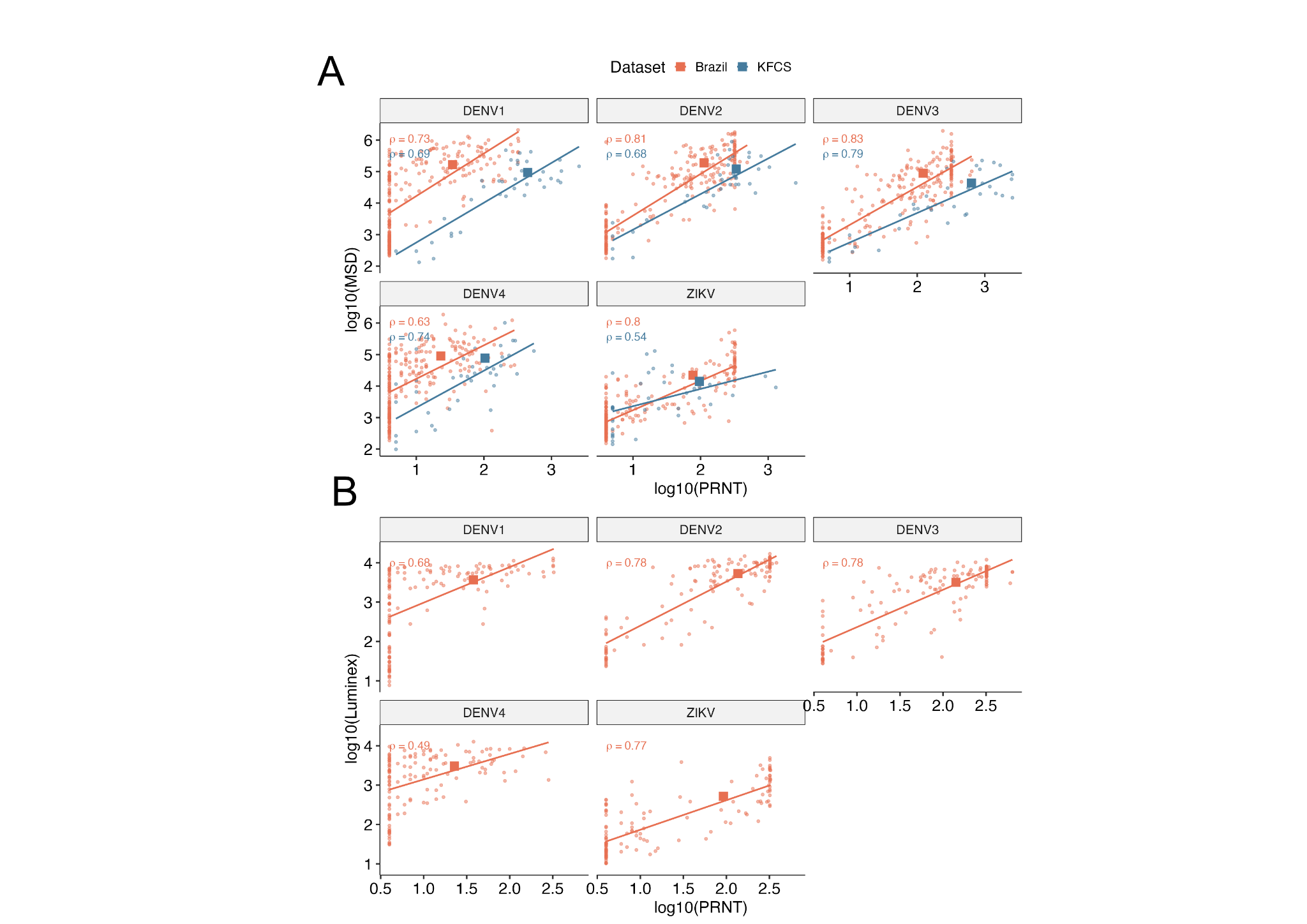

**Figure S5A.** Direct comparison of the predictive performance of various antigen and platform combinations using the cross-validated bootstrap approach for Q1 (DENV vs. no infection). Reported ∆AUC, ∆AUPRC, and -∆Brier are calculated by subtracting the AUC/AUPRC/Brier of the base antigen set (x-axis) from the comparison antigen set (y-axis), with blue and orange boxes suggesting better performance of the comparison and base antigen sets respectively. Significance is labeled using an asterisk.

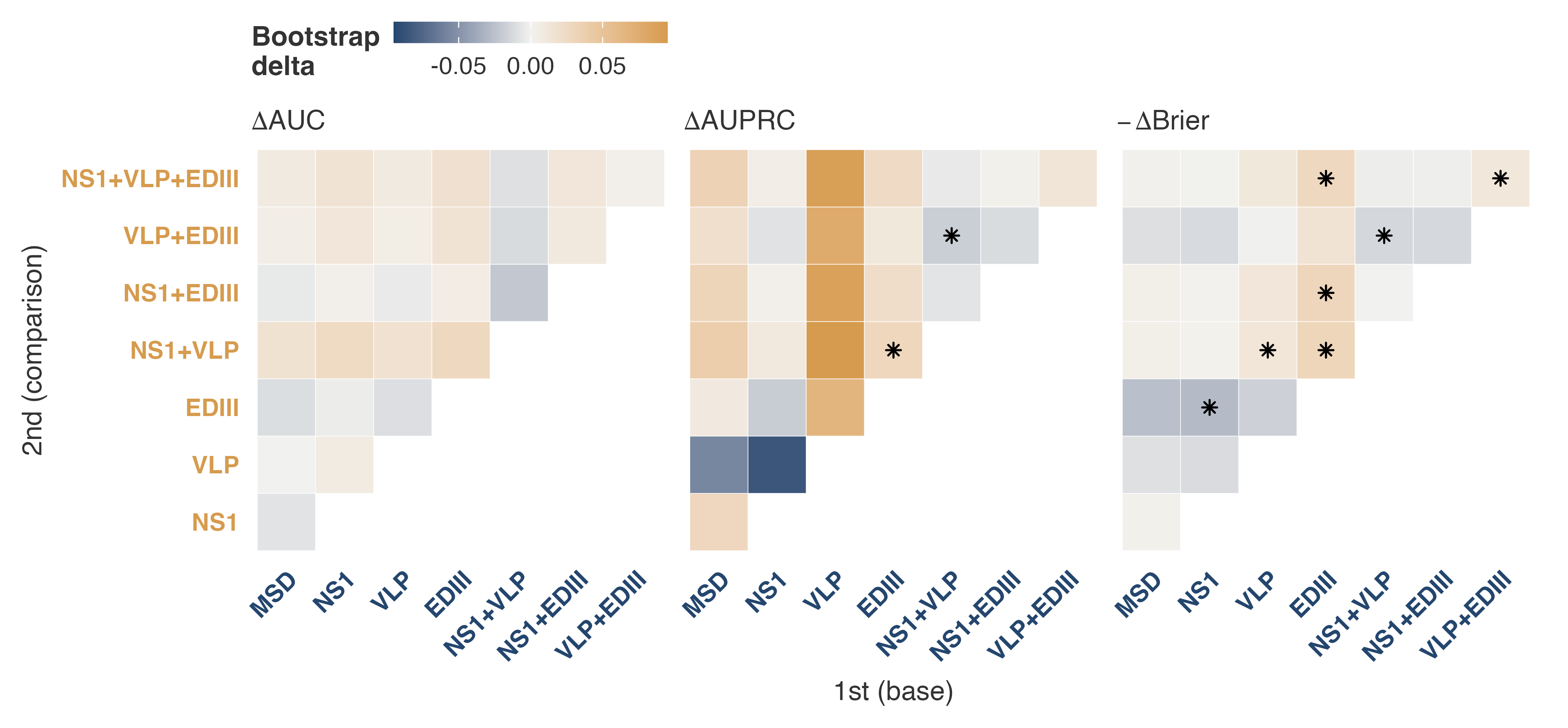

**Figure S5B.** Direct comparison of the predictive performance of various antigen and platform combinations using the cross-validated bootstrap approach for Q2 (ZIKV infection vs. no infection). Reported ∆AUC, ∆AUPRC, and -∆Brier are calculated by subtracting the AUC/AUPRC/Brier of the base antigen set (x-axis) from the comparison antigen set (y-axis), with blue and orange boxes suggesting better performance of the comparison and base antigen sets respectively. Significance is labeled using an asterisk.

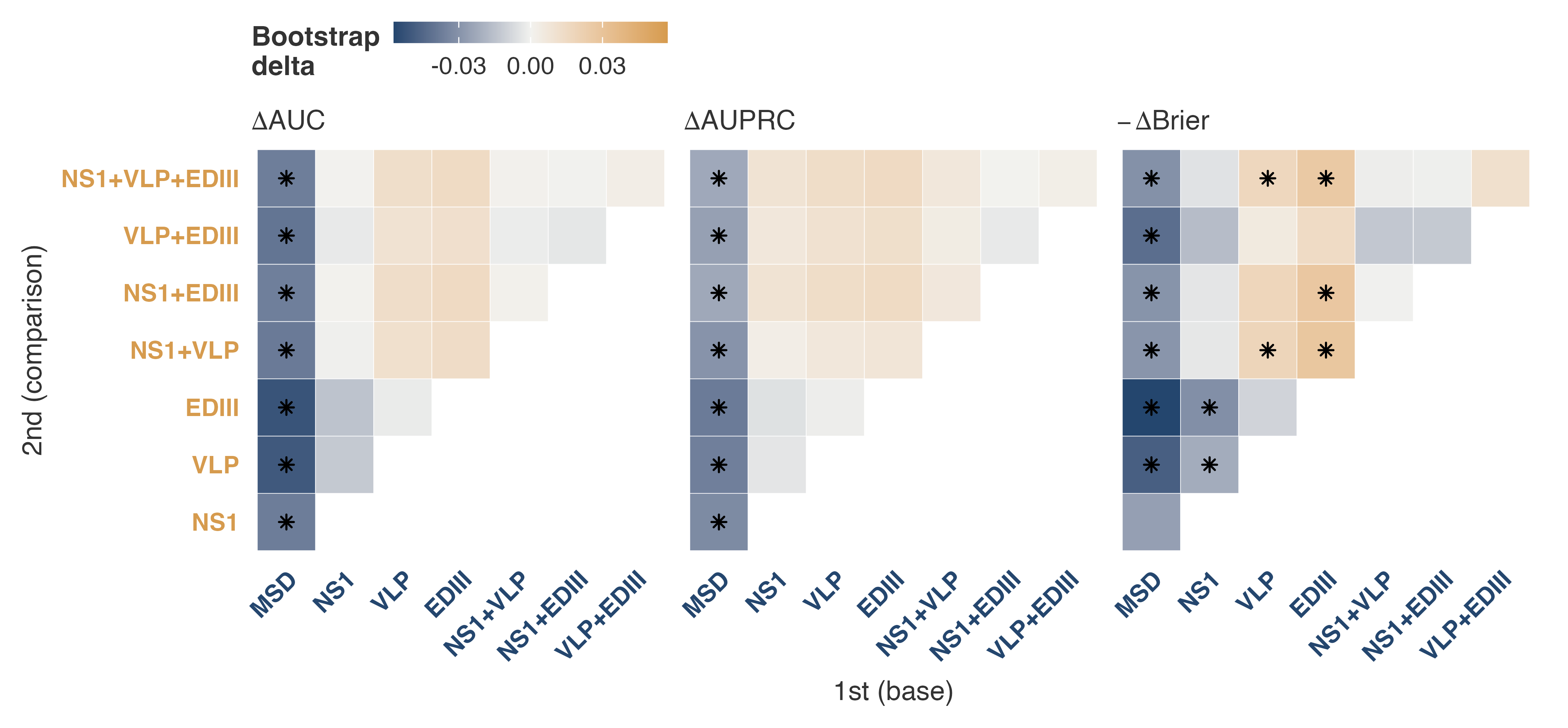

**Figure S5C.** Direct comparison of the predictive performance of various antigen and platform combinations using the cross-validated bootstrap approach for Q3 (flavivirus infection vs. no infection). Reported ∆AUC, ∆AUPRC, and -∆Brier are calculated by subtracting the AUC/AUPRC/Brier of the base antigen set (x-axis) from the comparison antigen set (y-axis), with blue and orange boxes suggesting better performance of the comparison and base antigen sets respectively. Significance is labeled using an asterisk.

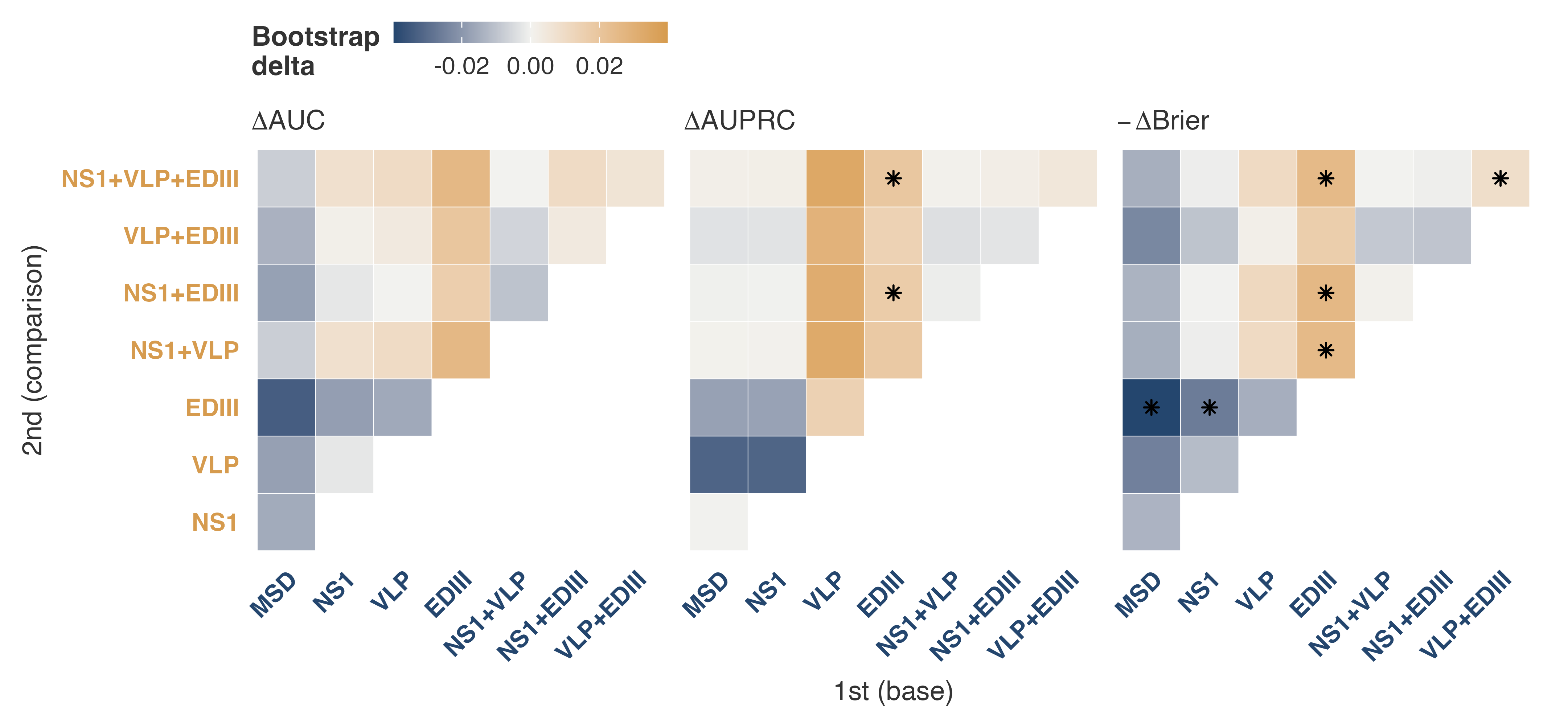

**Figure S5D.** Direct comparison of the predictive performance of various antigen and platform combinations using the cross-validated bootstrap approach for Q4 (DENV vs. ZIKV given infection). Reported ∆AUC, ∆AUPRC, and -∆Brier are calculated by subtracting the AUC/AUPRC/Brier of the base antigen set (x-axis) from the comparison antigen set (y-axis), with blue and orange boxes suggesting better performance of the comparison and base antigen sets respectively. Significance is labeled using an asterisk.

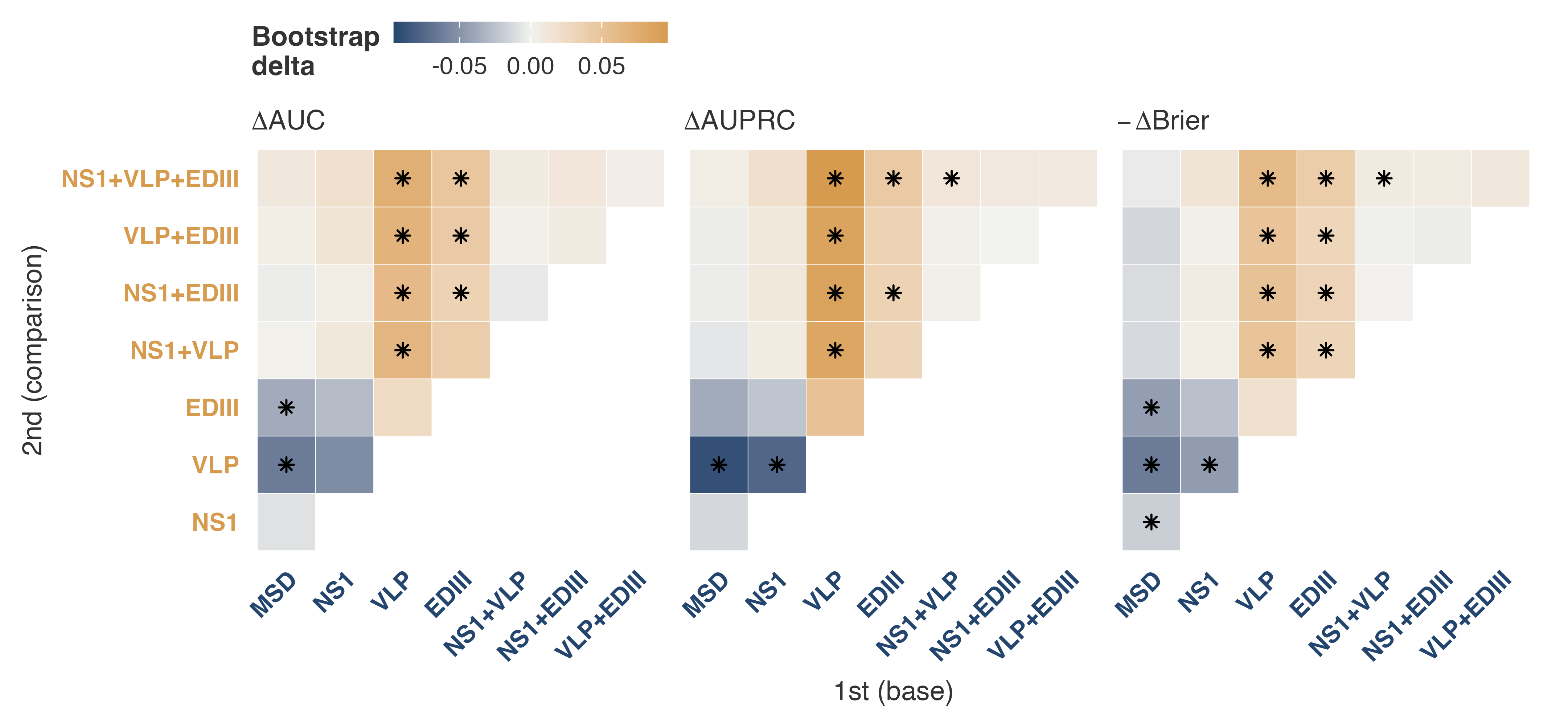

**Figure S5E.** Direct comparison of the predictive performance of various antigen and platform combinations using the cross-validated bootstrap approach for Q5 (DENV vs. ZIKV vs. no infection). Reported ∆AUC, ∆AUPRC, and -∆Brier are calculated by subtracting the AUC/AUPRC/Brier of the base antigen set (x-axis) from the comparison antigen set (y-axis), with blue and orange boxes suggesting better performance of the comparison and base antigen sets respectively. Significance is labeled using an asterisk.

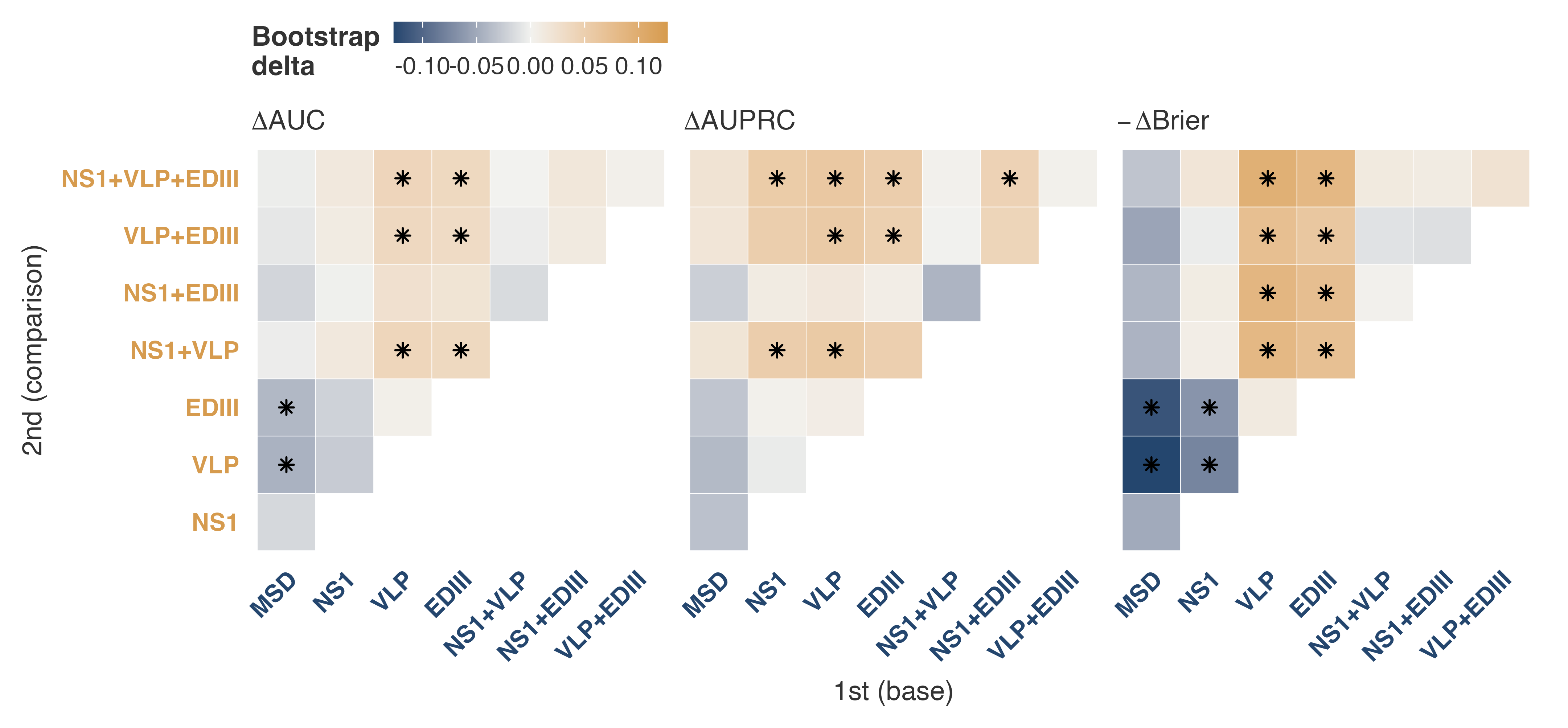

**Figure S5F.** Direct comparison of the predictive performance of various antigen and platform combinations using the cross-validated bootstrap approach for Q6 (DENV serotype prediction). Reported ∆AUC, ∆AUPRC, and -∆Brier are calculated by subtracting the AUC/AUPRC/Brier of the base antigen set (x-axis) from the comparison antigen set (y-axis), with blue and orange boxes suggesting better performance of the comparison and base antigen sets respectively. Significance is labeled using an asterisk.

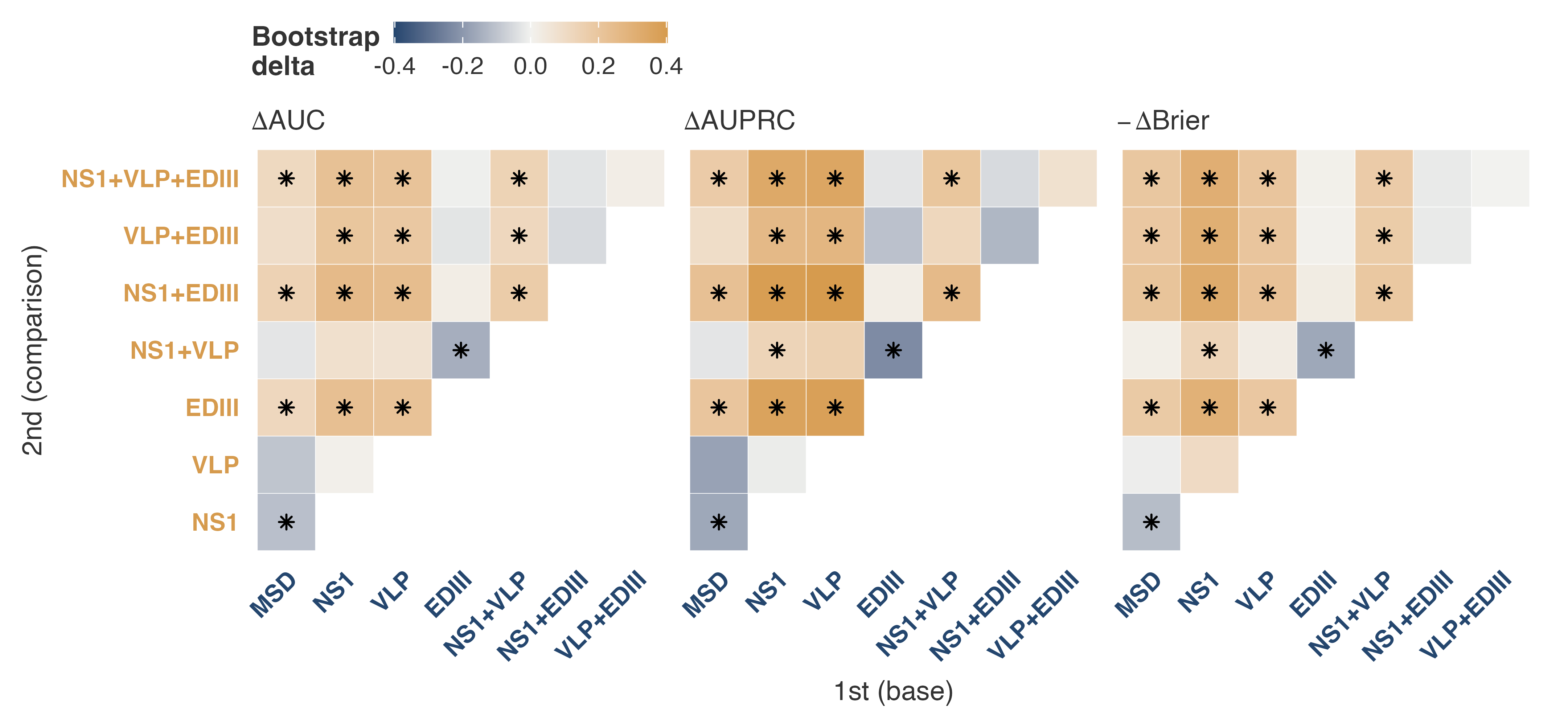

**Figure S6.** Inclusion of additional orthoflavivirus antigens and impact on prediction for Q1-Q6. Bootstrapped cross-validated differences in AUC, AUPRC, and negative Brier scores when using only available DENV and ZIKV in (A) Luminex compared to when adding available WNV, YFV, and USUV antigens and (B) MSD compared to when adding available JEV antigens. Means (point) and 95% confidence intervals (lines) are presented, with significance indicated by a filled in point. Positive delta demonstrates increased predictive capabilities after the incorporation of all available orthoflavivirus antigens by platform.

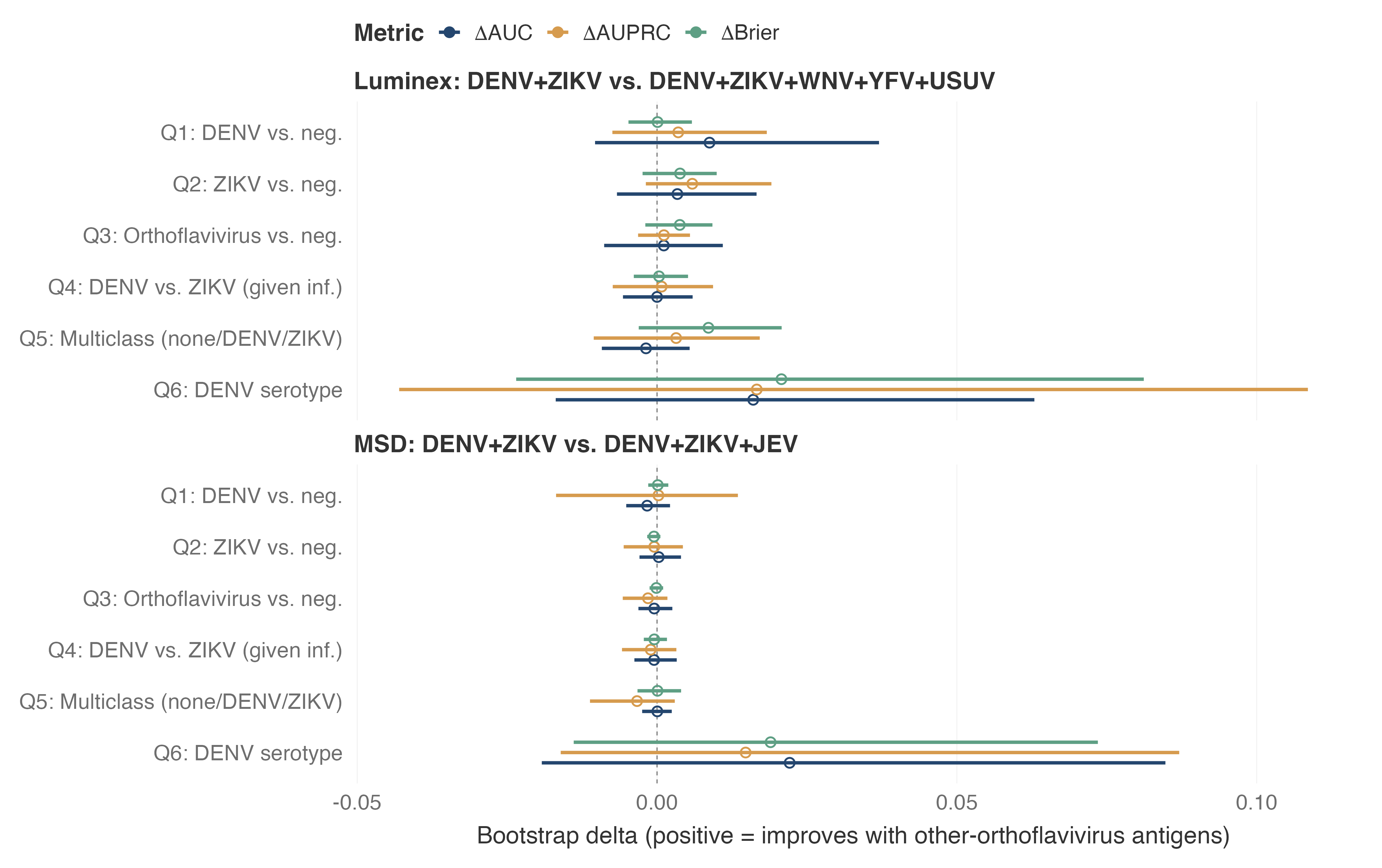

**Figure S7A.** Nested cross validated AUPRC for all six inference questions (Q1-Q6) conducted on the top-k Luminex (blue) or MSD (orange) antigens with the mean (solid points and lines) and 95% confidence bands across all classification model approaches.

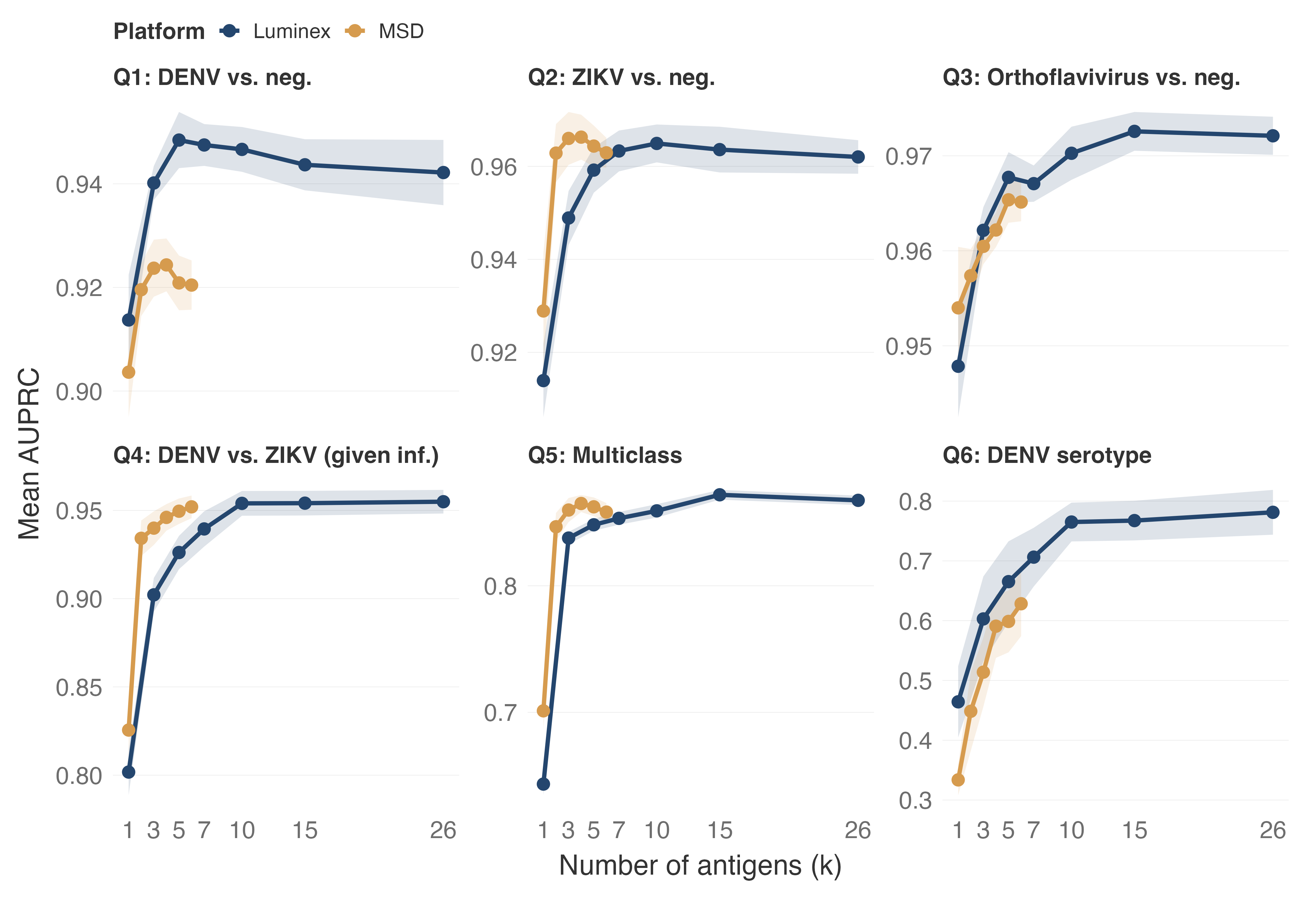

**Figure S7B.** Nested cross validated Brier score for all six inference questions (Q1-Q6) conducted on the top-k Luminex (blue) or MSD (orange) antigens with the mean (solid points and lines) and 95% confidence bands across all classification model approaches.

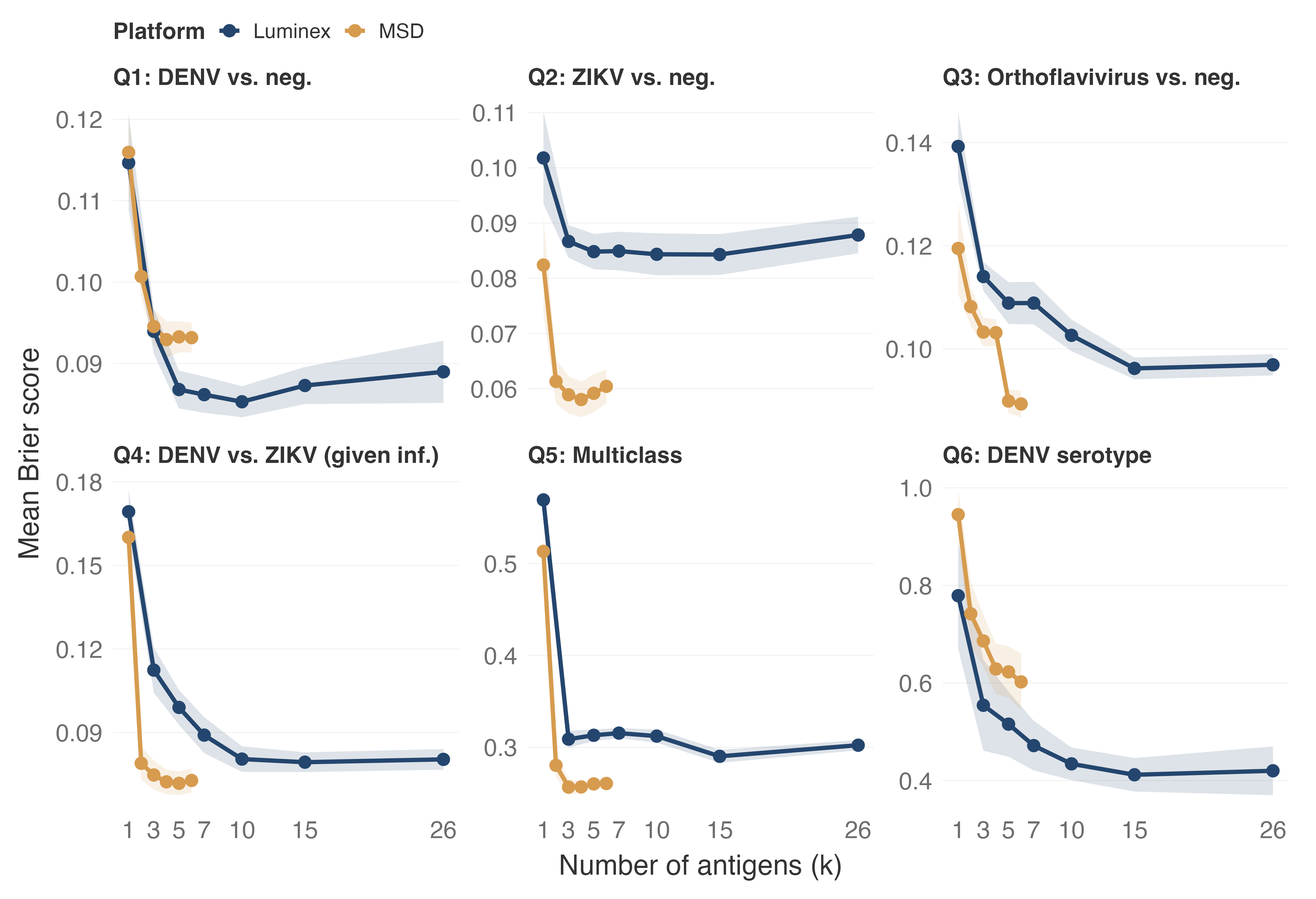

**Figure S8A.** Pre-interval serostatus and the predictive performance using AUC and macro-AUC for each platform.
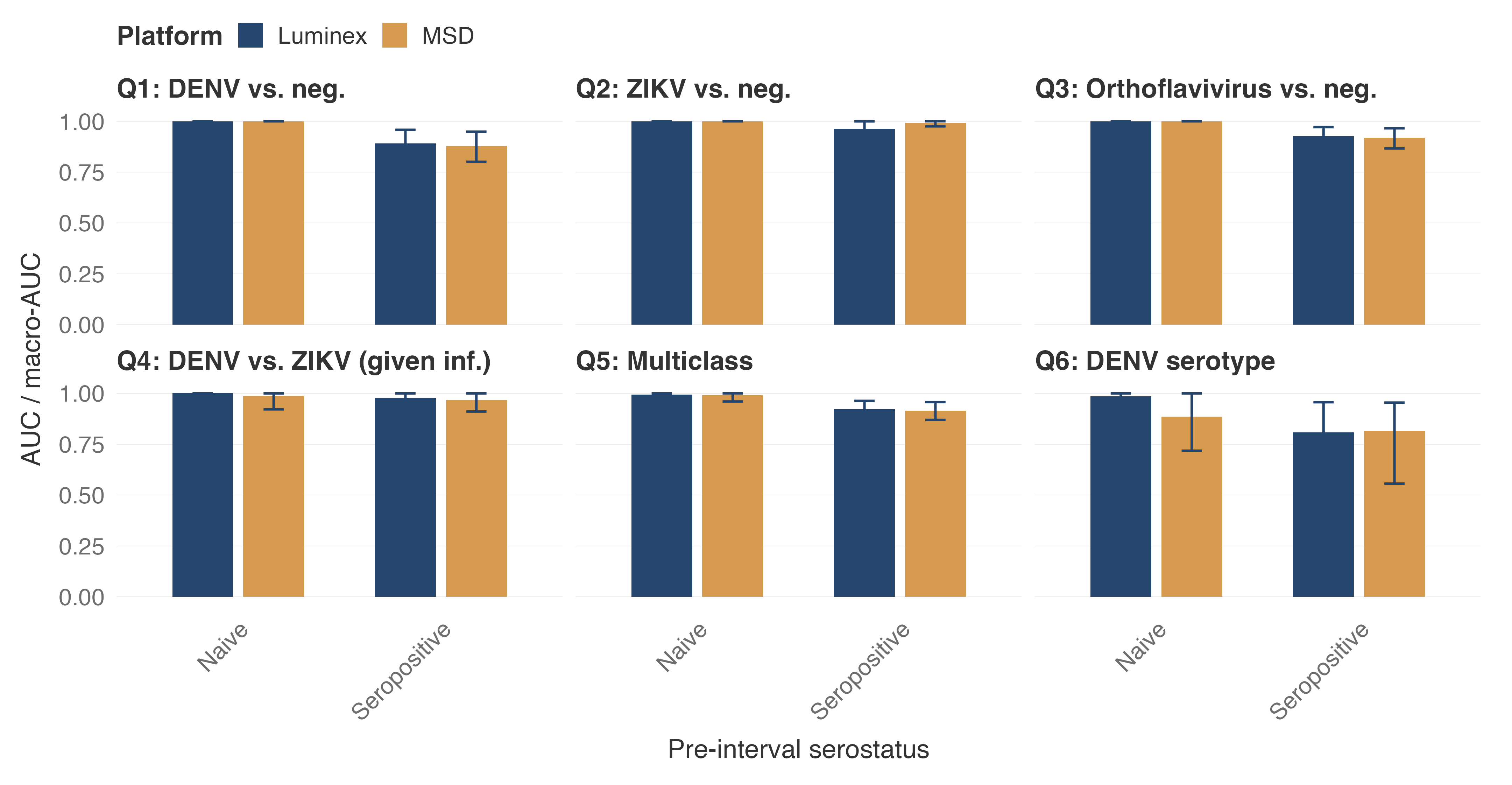

**Figure S8B.** Pre-interval serostatus and the predictive performance using AUPRC and macro-AUPRC for each platform.

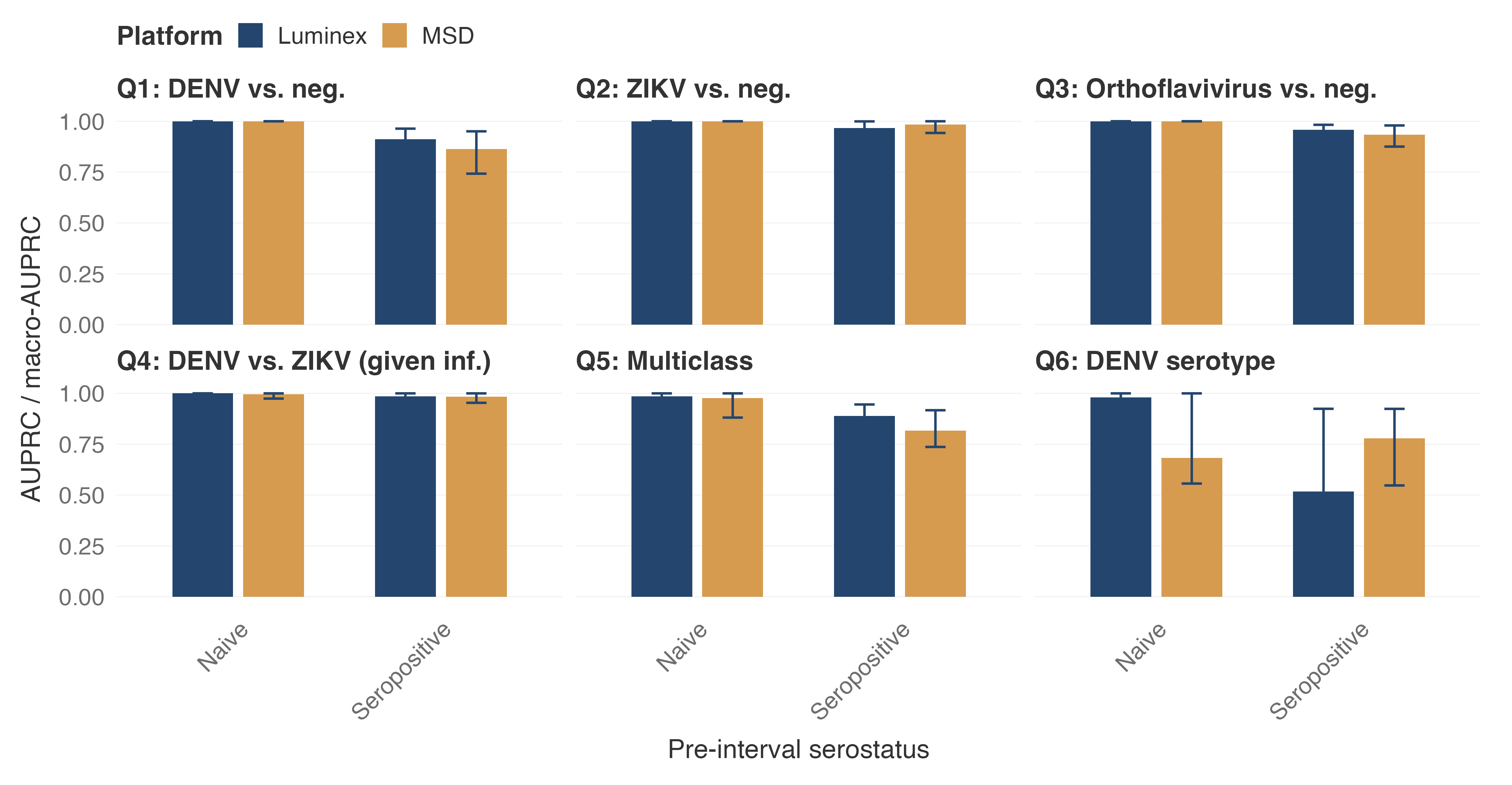

**Figure S8C.** Pre-interval serostatus and the predictive performance using Brier score for each platform.

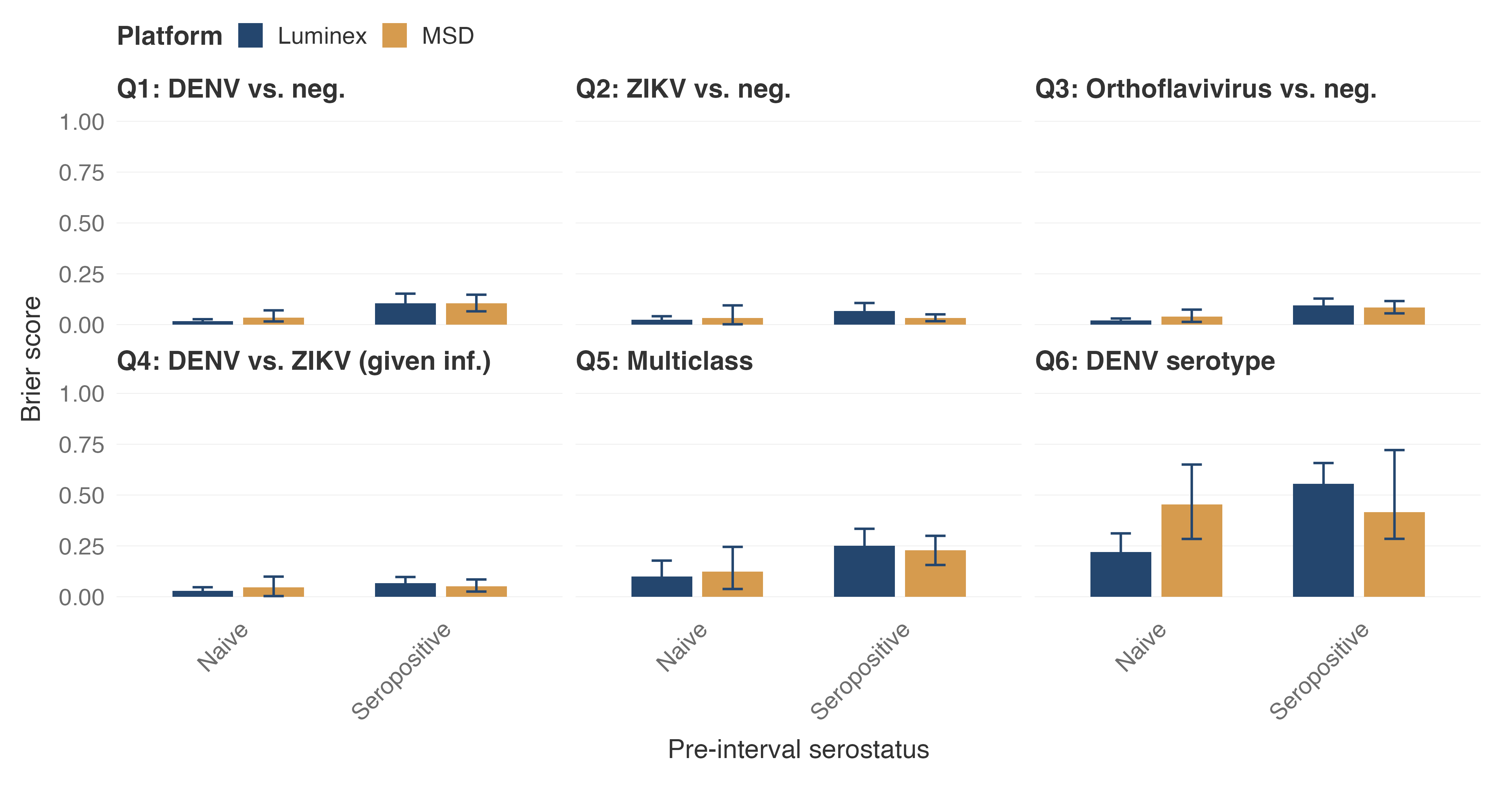

**Figure S9.** Impact of threshold used to define no-infection status on the classification accuracy of the Luminex (blue) and MSD (orange) platforms.

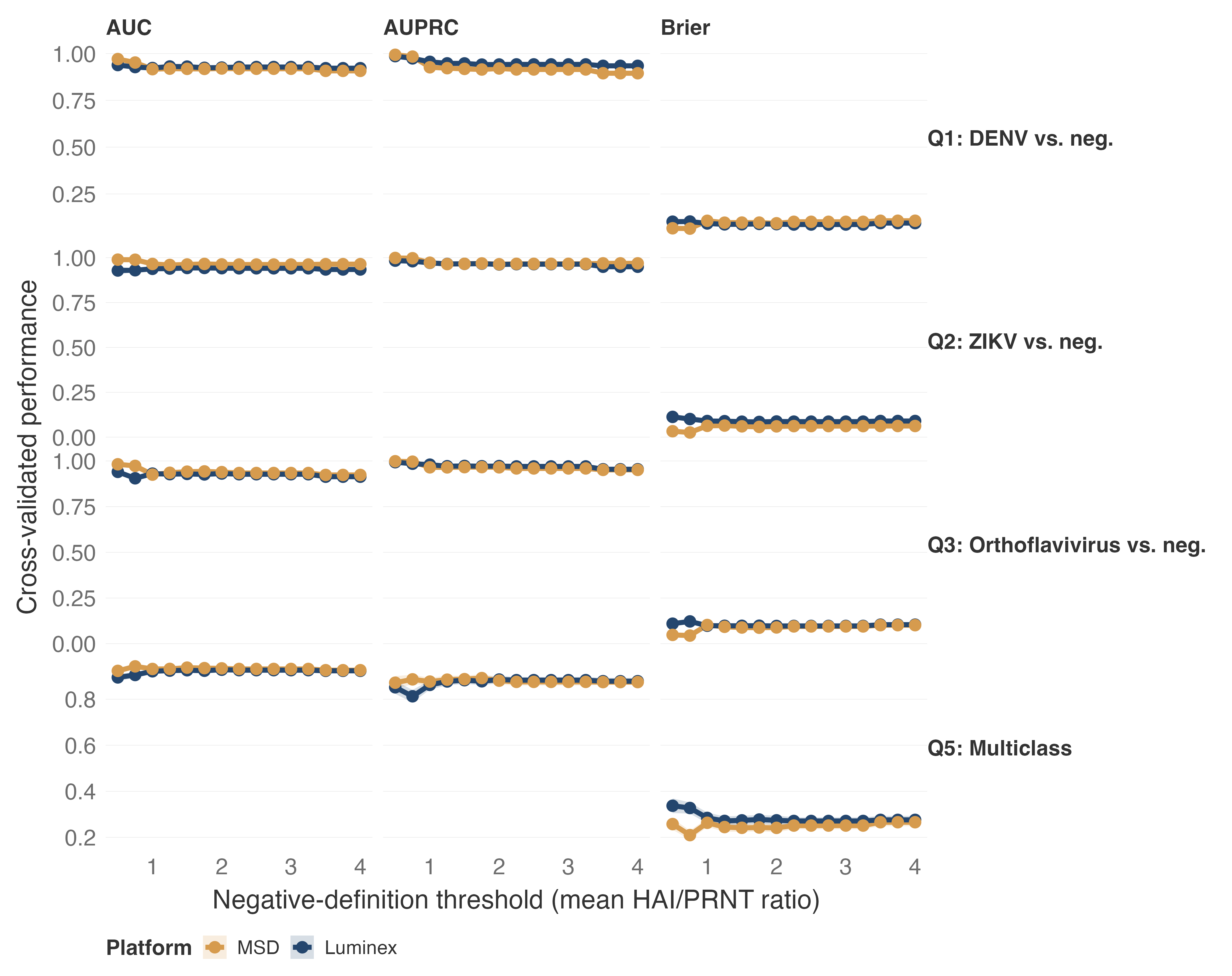

**Figure S10.** Antigen signal (log10) for the MSD assay across DENV1-4, geometric mean of DENV1-4, JEV, and ZIKV anti-NS1 IgG antigens colored by serostatus (seronegative, DENV+ only, ZIKV+ only, and DENV and ZIKV+). The lower triangle presents the pairwise response, the diagonal is the per-class density, while the upper triangle presents the Spearman correlation coefficient across all samples and per class.

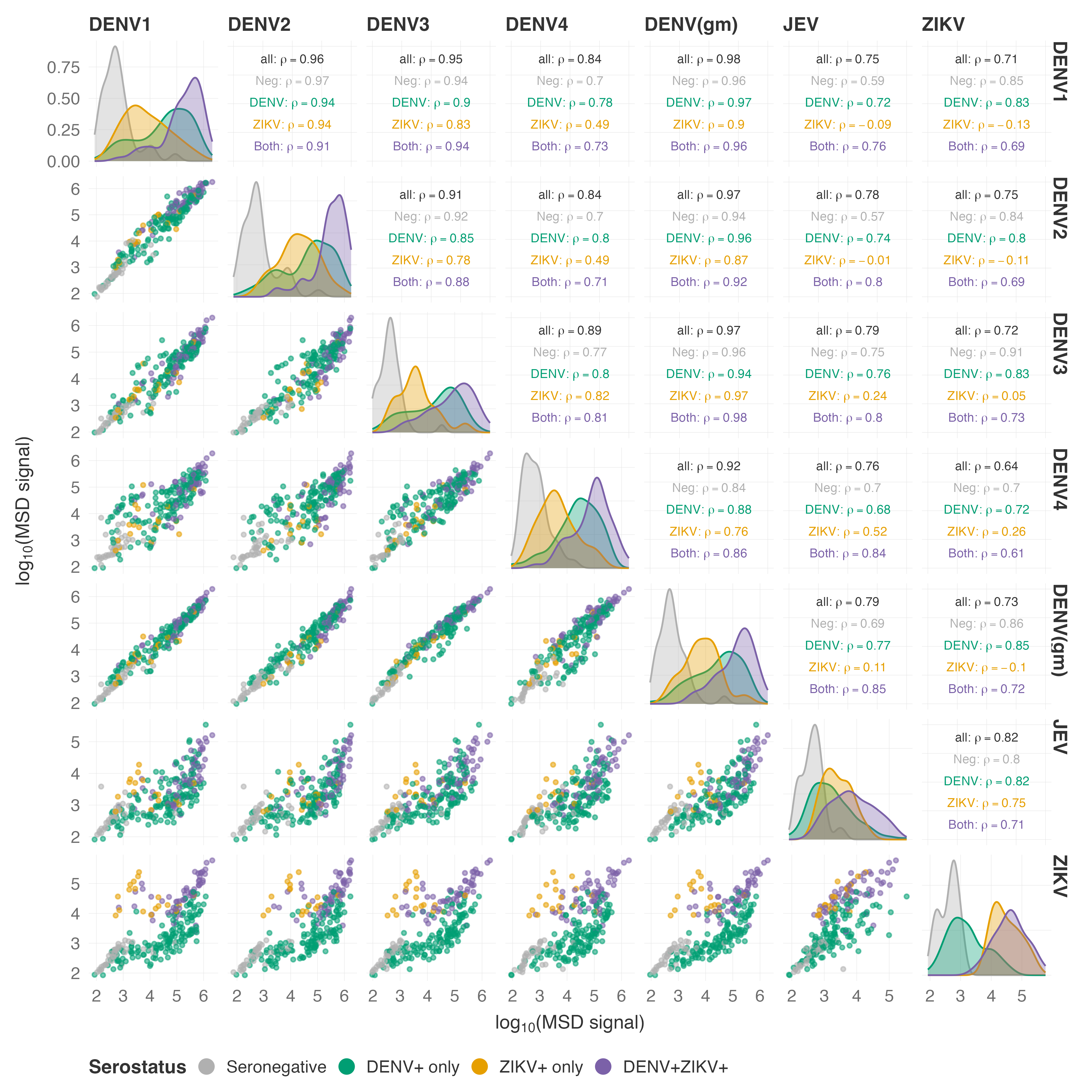

**Figure S11.** Antigen signal (log10) for the Luminex assay across DENV1-4, geometric mean of DENV1-4, JEV, ZIKV, USUV, WNV, and YFV anti-NS1 IgG antigens colored by serostatus (seronegative, DENV+ only, ZIKV+ only, and DENV and ZIKV+). The lower triangle presents the pairwise response, the diagonal is the per-class density, while the upper triangle presents the Spearman correlation coefficient across all samples and per class.

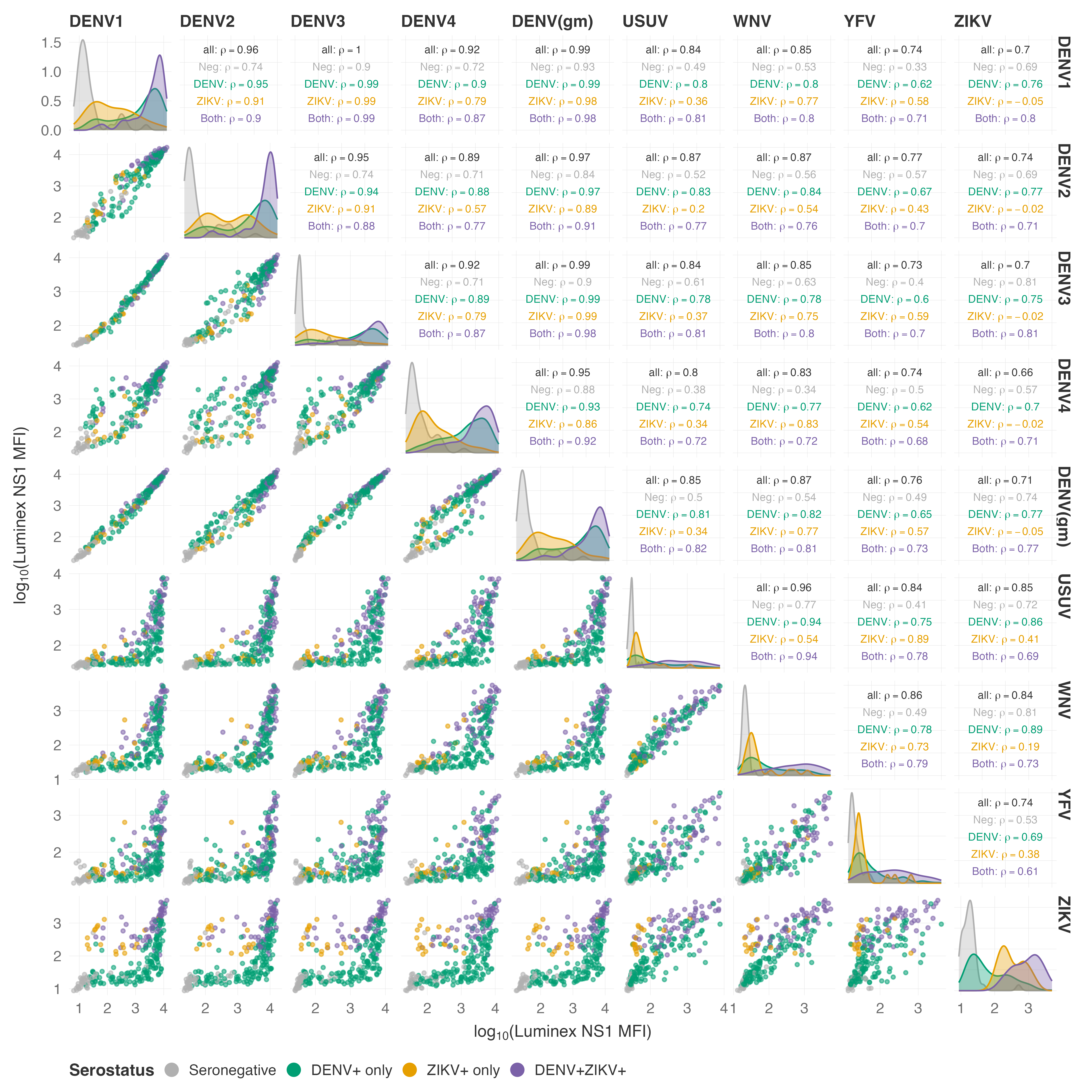

**Tables**

**Table S1.** Demographic Characteristics of Patient and Community Cohorts.

| **Cohorts (Subjects, samples)** | **Variable** | **% or median (IQR)** | **Ref.** |
| --- | --- | --- | --- |
| **Patients** |  |  |  |
| Zika cases from Brazil (n=26, 49) |  |  | ^[26]^ |
|  | Age (years) | 35 (16, 48) |  |
|  | Female Sex | 18 (69%) |  |
|  | Follow-up intervals (length in years) | 0.04 (0.03, 0.11) |  |
| Zika cases in US travelers (n=8, 40) |  |  | ^[28,29]^ |
|  | Age (years) | 38 (27, 38) |  |
|  | Female Sex | 5 (63%) |  |
|  | Follow-up intervals (length in years) | 0.23 (0.04, 0.70) |  |
| DHIM participants (n=12, 35) |  |  | ^[31–33]^ |
|  | Age (years) | 34.5 (28.8, 36.3) |  |
|  | Female Sex | 6 (50%) |  |
|  | Follow-up intervals (length in years) | 0.25 (0.08, 0.5) |  |
| **Community-based** |  |  |  |
| Pau da Lima, Brazil (n=124, 333) |  |  | ^[21]^ |
|  | Age (years) | 18 (12, 38) |  |
|  | Female Sex | 70 (56%) |  |
|  | Follow-up intervals (length in years) | 0.5 (0.5, 0.6) |  |
| Kamphaeng Phet, Thailand (n=50, 188) |  |  | ^[25]^ |
|  | Age (years) | 12 (1, 30) |  |
|  | Female Sex | 23 (46%) |  |
|  | Follow-up intervals (length in years) | 5.4 (4.0, 5.7) |  |

**Table S2.** List of arbovirus antigen names and suppliers analyzed on the Luminex and Mesoscale Discovery System (MSD) platforms.

| **Antigen name** | **Short name** | **Strain / Isolate Information** | **Supplier** | **Family** | **Catalogue number** | **Platform** |
| --- | --- | --- | --- | --- | --- | --- |
| Dengue 1 non structural protein 1 | DENV1 NS1 | Nauru/Western Pacific/1974 | Native antigen | Flaviviridae | DENV1-NS1-100 | MSD |
| Dengue 2 non structural protein 1 | DENV2 NS1 | Thailand/16681/84 | Native antigen | Flaviviridae | DENV2-NS1-100 | MSD |
| Dengue 3 non structural protein 1 | DENV3 NS1 | Sri Lanka D3/H/IMTSSA-SRI/2000/1266 | Native antigen | Flaviviridae | DENV3-NS1-100 | MSD |
| Dengue 4 non structural protein 1 | DENV4 NS1 | Dominica/814669/1981 | Native antigen | Flaviviridae | DENV4-NS1-100 | MSD |
| Zika non structural protein 1 | ZIKV NS1 | Suriname Z1106033 | Native antigen | Flaviviridae | ZIKVSU-NS1-100 | MSD |
| Japanese encephalitis non structural protein 1 | JEV NS1 | SA-14 | Native antigen | Flaviviridae | JEV-NS1-100 | MSD |
| Dengue 1 non structural protein 1 | DENV1 NS1 | Nauru/Western Pacific/1974 | Native antigen | Flaviviridae | DENV1-NS1-100 | Luminex |
| Dengue 1 virus-like particles | DENV1 VLP | Puerto Rico/US/BID-V853/1998 | Native antigen | Flaviviridae | DENVX4-VLP-100 | Luminex |
| SNAP-Dengue 1 domain III envelope protein | DENV1 EDIII + SNAP | FGA/NA d1d | In-house production – EVAg | Flaviviridae | 014P-03514 | Luminex |
| Dengue 2 non structural protein 1 | DENV2 NS1 | Thailand/16681/84 | Native antigen | Flaviviridae | DENV2-NS1-100 | Luminex |
| Dengue 2 virus-like particles | DENV2 VLP | Thailand/16681/84 | Native antigen | Flaviviridae | DENVX4-VLP-100 | Luminex |
| SNAP-Dengue 2 domain III envelope protein | DENV2 EDIII + SNAP | CS85-3 | In-house production – EVAg | Flaviviridae | 014P-03515 | Luminex |
| Dengue 3 non structural protein 1 | DENV3 NS1 | Sri Lanka D3/H/IMTSSA-SRI/2000/1266 | Native antigen | Flaviviridae | DENV3-NS1-100 | Luminex |
| Dengue 3 virus-like particles | DENV3 VLP | Sri Lanka D3/H/IMTSSA-SRI/2000/1266 | Native antigen | Flaviviridae | DENVX4-VLP-100 | Luminex |
| SNAP-Dengue 3 domain III envelope protein | DENV3 EDIII + SNAP | DENV-3/TH/BID-V2329/2001 | In-house production – EVAg | Flaviviridae | 014P-03516 | Luminex |
| Dengue 4 non structural protein 1 | DENV4 NS1 | Dominica/814669/1981 | Native antigen | Flaviviridae | DENV4-NS1-100 | Luminex |
| Dengue 4 virus-like particles | DENV4 VLP | Dominica/814669/1981 | Native antigen | Flaviviridae | DENVX4-VLP-100 | Luminex |
| SNAP-Dengue 4 domain III envelope protein | DENV4 EDIII + SNAP | CS101-1 | In-house production – EVAg | Flaviviridae | 014P-03517 | Luminex |
| Zika non structural protein 1 | ZIKV NS1 | Suriname Z1106033 | Native antigen | Flaviviridae | ZIKVSU-NS1-100 | Luminex |
| Zika virus-like particles | ZIKV VLP | Suriname Z1106033 | Native antigen | Flaviviridae | ALX35659.1 | Luminex |
| SNAP-Zika domain III envelope protein | ZIKV EDIII + SNAP | EC YAP | In-house production – EVAg | Flaviviridae | 014P-03522 | Luminex |
| Usutu non structural protein 1 | USUV NS1 | Vienna 2001 | Native antigen | Flaviviridae | USUV-NS1-100 | Luminex |
| SNAP-Usutu domain III envelope protein | USUV EDIII + SNAP | Usu973 | In-house production – EVAg | Flaviviridae | 017P-06227 | Luminex |
| West Nile non structural protein 1 | WNV NS1 | NY99 | Native antigen | Flaviviridae | WNV-NS1-100 | Luminex |
| SNAP-West Nile domain III envelope protein | WNV EDIII + SNAP | DES 1476-01 | In-house production – EVAg | Flaviviridae | 014P-03519 | Luminex |
| Yellow fever non structural protein 1 | YFV NS1 | 17D | Native antigen | Flaviviridae | YFV-NS1-100 | Luminex |
| SNAP-Yellow fever domain III envelope protein | YFV EDIII + SNAP | Asibi | In-house production – EVAg | Flaviviridae | 014P-03520 | Luminex |
| Chikungunya soluble ectodomain E2 | CHIKV E2 | Senegal 37997 | Native antigen | Togaviridae | REC31617-100 | Luminex |
| Chikungunya virus-like particles | CHIKV VLP | Senegal 37997 | Native antigen | Togaviridae | CHIKV-VLP-100 | Luminex |
| O’nyong nyong soluble ectodomain E2 | ONNV E2 | SG650 | Clinisciences | Togaviridae | IT-022-006Ep | Luminex |
| Crimean-Congo hemorrhagic fever nucleoprotein | CCHFV NP | Recombinant NP_950237, amino acids 2-482 | Native antigen | Nairoviridae | REC31639 | Luminex |
| Rift Valley fever nucleoprotein | RVFV NP | ZH-548 | Native antigen | Phenuiviridae | REC31640-100 | Luminex |
| Bovine serum albumin | BSA | – |  | Control |  | Luminex |
| SNAP control | SNAP | – | In-house production – EVAg | Control | – | Luminex |

The Luminex panel additionally included 21 antigens targeting non-arboviral. These analytes were measured in the same wells but were not included in the analyses presented here.

**Table S3.** Spearman's correlation between MSD and Luminex NS1 IgG panels across each dataset and pathogen.

| **Pathogen** | **DHIM** | **KFCS** | **Brazil** | **Brazil-hosp** | **US Travelers** | **All** |
| --- | --- | --- | --- | --- | --- | --- |
| DENV-1 | 0.83 | 0.91 | 0.88 | 0.97 | 0.95 | 0.92 |
| DENV-2 | 0.85 | 0.93 | 0.89 | 0.98 | 0.99 | 0.93 |
| DENV-3 | 0.94 | 0.91 | 0.88 | 0.97 | 0.94 | 0.92 |
| DENV-4 | 0.77 | 0.92 | 0.86 | 0.96 | 0.92 | 0.91 |
| ZIKV | 0.21 | 0.85 | 0.84 | 0.97 | 0.96 | 0.89 |
| All | 0.81 | 0.91 | 0.89 | 0.97 | 0.96 | 0.91 |

**Table S4.** Correlation structure between MSD (NS1 IgG), Luminex (NS1, VLP, and EDIII IgG), HAI, and PRNT for DENV1-4 and ZIKV.

| **Reference assay** | **Comparison** | **Cohort** | **ρ (95% CI)** |
| --- | --- | --- | --- |
| MSD NS1 IgG | Luminex NS1 | Brazil | 0.87 (0.84-0.89) |
|  | Luminex NS1 | Brazil PCR | 0.97 (0.96-0.98) |
|  | Luminex NS1 | DHIM | 0.66 (0.21-0.91) |
|  | Luminex NS1 | KFCS | 0.94 (0.90-0.96) |
|  | Luminex NS1 | US Travelers | 0.95 (0.92-0.99) |
|  | Luminex VLP | Brazil | 0.70 (0.65-0.73) |
|  | Luminex VLP | Brazil PCR | 0.88 (0.83-0.92) |
|  | Luminex VLP | DHIM | 0.66 (0.60-0.73) |
|  | Luminex VLP | KFCS | 0.74 (0.63-0.78) |
|  | Luminex VLP | US Travelers | 0.81 (0.55-0.91) |
|  | Luminex EDIII | Brazil | 0.66 (0.59-0.73) |
|  | Luminex EDIII | Brazil PCR | 0.78 (0.74-0.83) |
|  | Luminex EDIII | DHIM | 0.35 (-0.05-0.85) |
|  | Luminex EDIII | KFCS | 0.69 (0.58-0.74) |
|  | Luminex EDIII | US Travelers | 0.73 (0.56-0.83) |
| HAI | Luminex NS1 | KFCS | 0.78 (0.73-0.79) |
|  | Luminex VLP | KFCS | 0.92 (0.89-0.96) |
|  | Luminex EDIII | KFCS | 0.73 (0.66-0.81) |
|  | MSD NS1 IgG | KFCS | 0.72 (0.57-0.78) |
| PRNT | Luminex NS1 | Brazil | 0.70 (0.49-0.78) |
|  | Luminex VLP | Brazil | 0.71 (0.58-0.82) |
|  | Luminex EDIII | Brazil | 0.65 (0.56-0.74) |
|  | MSD NS1 IgG | Brazil | 0.76 (0.63-0.83) |
|  | MSD NS1 IgG | KFCS | 0.69 (0.54-0.79) |

**Table S5.** Performance of each assay across the six classification questions, all metrics. Baseline metrics present the expected performance of a random classifier (accounting for distribution of outcomes) to provide reference to the other scores.

| **Classification** | **MSD AUC** | **MSD AUPRC** | **MSD Brier** | **Luminex AUC** | **Luminex AUPRC** | **Luminex Brier** | **Baseline AUC** | **Baseline AUPRC** | **Baseline Brier** |
| --- | --- | --- | --- | --- | --- | --- | --- | --- | --- |
| DENV infection vs no infection | 0.92 (0.91-0.93) | 0.92 (0.89-0.94) | 0.09 (0.10-0.08) | 0.93 (0.92-0.93) | 0.94 (0.93-0.95) | 0.09 (0.09-0.09) | 0.50 | 0.46 | 0.25 |
| ZIKV infection vs no infection | 0.96 (0.93-0.98) | 0.96 (0.93-0.98) | 0.06 (0.07-0.05) | 0.94 (0.94-0.94) | 0.96 (0.96-0.96) | 0.09 (0.09-0.09) | 0.50 | 0.57 | 0.25 |
| Orthoflavivirus vs no infection | 0.94 (0.93-0.95) | 0.97 (0.94-0.98) | 0.09 (0.09-0.08) | 0.93 (0.93-0.93) | 0.97 (0.97-0.97) | 0.10 (0.10-0.09) | 0.50 | 0.69 | 0.25 |
| DENV vs ZIKV given infection | 0.96 (0.96-0.96) | 0.95 (0.95-0.96) | 0.07 (0.08-0.07) | 0.96 (0.96-0.98) | 0.95 (0.94-0.97) | 0.08 (0.09-0.07) | 0.50 | 0.40 | 0.25 |
| DENV serotype given DENV infection | 0.73 (0.61-0.90) | 0.63 (0.48-0.84) | 0.60 (0.85-0.36) | 0.87 (0.84-0.93) | 0.78 (0.72-0.88) | 0.42 (0.58-0.26) | 0.50 | 0.33 | 0.67 |
| DENV vs ZIKV vs no infection | 0.92 (0.91-0.93) | 0.86 (0.84-0.88) | 0.26 (0.28-0.24) | 0.92 (0.91-0.93) | 0.87 (0.86-0.89) | 0.30 (0.38-0.26) | 0.50 | 0.33 | 0.67 |

**Table S6.** Antigen importance ranking by platform and classification question. Cell values are mean Gini-importance rank (1 = most important) across nested cross-validation folds; rows are ordered by average rank across all six questions within each platform.

| **Platform** | **Antigen** | **Q1** | **Q2** | **Q3** | **Q4** | **Q5** | **Q6** |
| --- | --- | --- | --- | --- | --- | --- | --- |
| Luminex | ZIKV_NS1 | 17.6 | 1.1 | 10.8 | 1.0 | 1.0 | 8.3 |
|  | DENV3_VLP | 7.3 | 8.8 | 6.3 | 7.2 | 7.0 | 3.9 |
|  | DENV3_NS1 | 1.8 | 9.5 | 3.6 | 8.0 | 4.8 | 14.1 |
|  | DENV2_VLP | 6.8 | 12.4 | 6.4 | 6.3 | 7.2 | 5.7 |
|  | DENV1_NS1 | 3.0 | 14.1 | 7.7 | 3.1 | 4.3 | 14.3 |
|  | ZIKV_VLP | 4.1 | 2.9 | 1.3 | 16.2 | 4.0 | 18.3 |
|  | DENV1_VLP | 8.6 | 7.7 | 6.6 | 9.6 | 9.1 | 5.5 |
|  | DENV4_VLP | 7.7 | 7.8 | 6.2 | 10.9 | 8.6 | 6.3 |
|  | DENV2_NS1 | 2.2 | 8.6 | 3.5 | 8.8 | 5.0 | 20.5 |
|  | USUV_NS1 | 16.8 | 2.9 | 9.6 | 17.7 | 13.5 | 4.5 |
|  | DENV4_NS1 | 5.5 | 16.2 | 8.0 | 8.2 | 9.4 | 20.0 |
|  | DENV3_DIII | 11.2 | 21.2 | 20.9 | 3.3 | 9.2 | 4.8 |
|  | DENV1_DIII | 8.7 | 20.9 | 17.0 | 7.3 | 12.7 | 3.9 |
|  | WNV_NS1 | 18.0 | 6.6 | 11.7 | 18.4 | 15.0 | 6.0 |
|  | ZIKV_DIII | 24.4 | 4.4 | 18.5 | 5.5 | 10.4 | 18.0 |
|  | YFV_NS1 | 19.0 | 10.2 | 14.1 | 17.1 | 18.3 | 12.4 |
|  | USUV_DIII | 13.2 | 10.9 | 13.2 | 19.3 | 16.6 | 20.1 |
|  | WNV_DIII | 13.4 | 17.7 | 16.8 | 19.0 | 18.2 | 18.1 |
|  | ONNV_E2 | 18.0 | 17.0 | 16.8 | 17.7 | 18.2 | 21.0 |
|  | DENV2_DIII | 16.6 | 22.8 | 23.5 | 12.3 | 18.4 | 15.0 |
|  | DENV4_DIII | 14.4 | 21.4 | 18.9 | 20.2 | 20.7 | 21.9 |
|  | YFV_DIII | 21.7 | 21.9 | 23.5 | 21.5 | 23.2 | 11.1 |
|  | CHIKV_VLP | 21.9 | 20.4 | 22.5 | 22.6 | 23.6 | 19.0 |
|  | CCHFV_NP | 22.3 | 22.2 | 20.5 | 24.6 | 24.0 | 16.8 |
|  | RVFV | 22.5 | 21.4 | 20.5 | 23.2 | 24.8 | 20.1 |
|  | CHIKV_E2 | 24.4 | 19.9 | 22.5 | 22.0 | 23.7 | 21.3 |
| MSD | DENV1 | 2.6 | 3.0 | 2.2 | 2.3 | 2.2 | 4.0 |
|  | DENV3 | 2.5 | 3.5 | 2.6 | 2.8 | 3.6 | 1.5 |
|  | ZIKV | 5.4 | 1.1 | 5.0 | 1.0 | 1.5 | 3.0 |
|  | DENV2 | 2.0 | 2.5 | 1.5 | 4.1 | 2.8 | 5.5 |
|  | DENV4 | 2.8 | 5.2 | 3.8 | 4.8 | 4.9 | 4.3 |
|  | JEV | 5.6 | 5.7 | 5.9 | 5.9 | 6.0 | 2.7 |

**Table S7.** Performance of each antigen panel on classification of four-class cross-sectional serostatus (seronegative vs. DENV vs. ZIKV vs. DENV+ZIKV) with 262 samples from 132 subjects (seronegative n=39, DENV n=145, ZIKV n=18, DENV+ZIKV n=60). The baseline score is presented for reference.

| **Panel** | **Antigens** | **AUC** | **AUPRC** | **Brier** |
| --- | --- | --- | --- | --- |
| MSD | 6 | 0.93 (0.90-0.96) | 0.80 (0.71-0.89) | 0.31 (0.24-0.41) |
| Luminex NS1 | 8 | 0.91 (0.86-0.95) | 0.76 (0.69-0.84) | 0.35 (0.27-0.44) |
| Luminex VLP | 6 | 0.88 (0.84-0.91) | 0.68 (0.61-0.76) | 0.45 (0.38-0.52) |
| Luminex EDIII | 8 | 0.88 (0.84-0.91) | 0.71 (0.62-0.78) | 0.44 (0.37-0.51) |
| Luminex NS1 + VLP | 14 | 0.91 (0.87-0.95) | 0.75 (0.68-0.83) | 0.35 (0.27-0.44) |
| Luminex NS1 + EDIII | 16 | 0.92 (0.89-0.95) | 0.77 (0.69-0.85) | 0.35 (0.27-0.43) |
| Luminex VLP + EDIII | 14 | 0.90 (0.87-0.93) | 0.73 (0.66-0.81) | 0.39 (0.31-0.46) |
| Luminex full panel | 26 | 0.92 (0.88-0.95) | 0.77 (0.70-0.85) | 0.35 (0.27-0.43) |
| *Baseline* | *--* | *0.50* | *0.25* | *0.75* |
